# BRAN learns a unified patient representation from incomplete blood, retinal, and clinical data

**DOI:** 10.64898/2026.12.21.26370686

**Authors:** Ethan Wu, Justin O. Navidzadeh, Caleb Ellington, Eran Segal, José-Alain Sahel, Jay Chhablani, Eric P. Xing

**Affiliations:** Carnegie Mellon University, Pittsburgh, PA, USA; University of Pittsburgh and Carnegie Mellon University Medical Scientist Training Program, Pittsburgh, PA, USA; Department of Computer Science and Applied Mathematics, Weizmann Institute of Science, Rehovot, Israel; Mohamed bin Zayed University of Artificial Intelligence, Abu Dhabi, UAE; Department of Ophthalmology, University of Pittsburgh School of Medicine, Pittsburgh, PA, USA; NetraMind Innovations, Pittsburgh, PA, USA; GenBio AI, Palo Alto, CA, USA

## Abstract

A complete picture of a patient’s health requires many measurements, yet most AI systems learn from one data type and need complete inputs. We present BRAN, a deep learning method that learns from complete and incomplete blood, retinal and clinical records, builds unified patient representations from any combination of measurements, and imputes missing ones. In 1,928 AI-READI participants, BRAN detected 26 conditions (macro AUROC 0.703) and stayed ahead of gradient boosting and imputation baselines as clinical fields were removed, and its embedding readout (0.695) outperformed four single-modality foundation models. With all blood count measurements removed, BRAN estimated each with lower error than median imputation. Without retinal input, frozen BRAN embeddings were associated with liver stiffness and mortality in NHANES and performed like raw-measurement baselines in external KNHANES (macro AUROC 0.731) and INSPIRE (AUROC 0.942) cohorts. BRAN is a step toward a unified model of patient health that tolerates missing measurements.

## Introduction

Blood panels and retinal images are among the most common measurements in medicine. Models trained on retinal photographs can estimate cardiovascular risk factors, suggesting that these images contain information about physiology beyond the eye.^1,2^ Conversely, models trained on prior clinical records can identify systemic disease associations of ocular disease, including early-onset age-related macular degeneration and idiopathic epiretinal membrane.^3,4^ In hospital data, ophthalmic diagnoses and blood counts carry non-redundant information about systemic disease, with blood counts leading for hematologic and infectious disease and the eye adding signal mainly for neurological and microvascular disease.^5^ Each modality carries information about the other, yet they are gathered by different specialties, at different visits, in different people, leading to incomplete records. Connecting them through a common patient representation could reveal more than either measurement alone.

A machine learning model that produces useful patient representations should support a variety of clinical questions without retraining on every task or condition. Foundation models do this by learning a general representation once and reusing it across tasks,^6^ and encoder-decoder models can map that representation back to measurements.^7^ Encodings from a patient foundation model could support early detection, stratification and the discovery of patient subgroups, and decoding them back into measurements could estimate missing clinical information without additional testing.

RETFound demonstrates that a representation learned from retinal images can help predict ocular and systemic diseases.^8^ VisionFM and EyeCLIP extend ophthalmic representation learning across imaging modalities and downstream applications.^9,10^ GluFormer shows that continuous glucose measurements can support applications beyond glucose forecasting.^11^ Multimodal patient representations such as APOLLO^12^ now span entire hospital records, but are built from in-system data and have not been tested against the retina. Additionally, multimodal generative models offer approaches for learning from partially observed data.^13^ MultiVI and scVAEIT have demonstrated strategies for integrating incomplete molecular modalities,^14,15^ while PULSE uses a person’s earlier visits to fill in later missing measurements, and it has also linked retinal photographs with blood tests to improve disease prediction.^16^ To our knowledge, none of these studies has reported erasing a whole measured laboratory panel and recovering it from the retina and the remaining clinical fields, scored against the measured values, in a model trained across sources that held different subsets of inputs.

One reason for this gap is that AI training typically requires many paired measurements, while clinical datasets rarely hold complete data for most patients. Blood measurements, retinal images and other clinical observations are often collected months or years apart, if they are collected at all. A representation that requires every modality would therefore exclude many patients and limit its usefulness in routine care. A patient representation should instead learn from incomplete records and remain useful regardless of which measurements are available.

Here, we introduce BRAN (Blood Retinal Atlas Network), a machine learning framework that learns a unified patient representation from any combination of available measurements and imputes those that are missing. As a proof of concept, we train BRAN on retinal images, blood measurements and clinical information. We evaluate BRAN’s ability to detect systemic diseases, impute missing blood measurements and identify patterns associated with clinical outcomes across several independent datasets and healthcare settings, including when measurements or whole modalities are removed.

## Results

### BRAN learns a unified patient representation from complete and incomplete records

BRAN learns reusable digital patient embeddings from available combinations of retinal, blood and clinical observations (Fig. 1). We trained BRAN using paired multimodal observations from AI-READI,^17,18^ retinal photographs from BRSET,^19^ and blood and clinical records from MIMIC-III,^20^ MIMIC-IV,^21^ eICU,^22^ NWICU^23^ and NHANES^24^ (Fig. 1a). Participants with incomplete observations can therefore contribute to training without fully completed data modalities.

**Figure 1.**
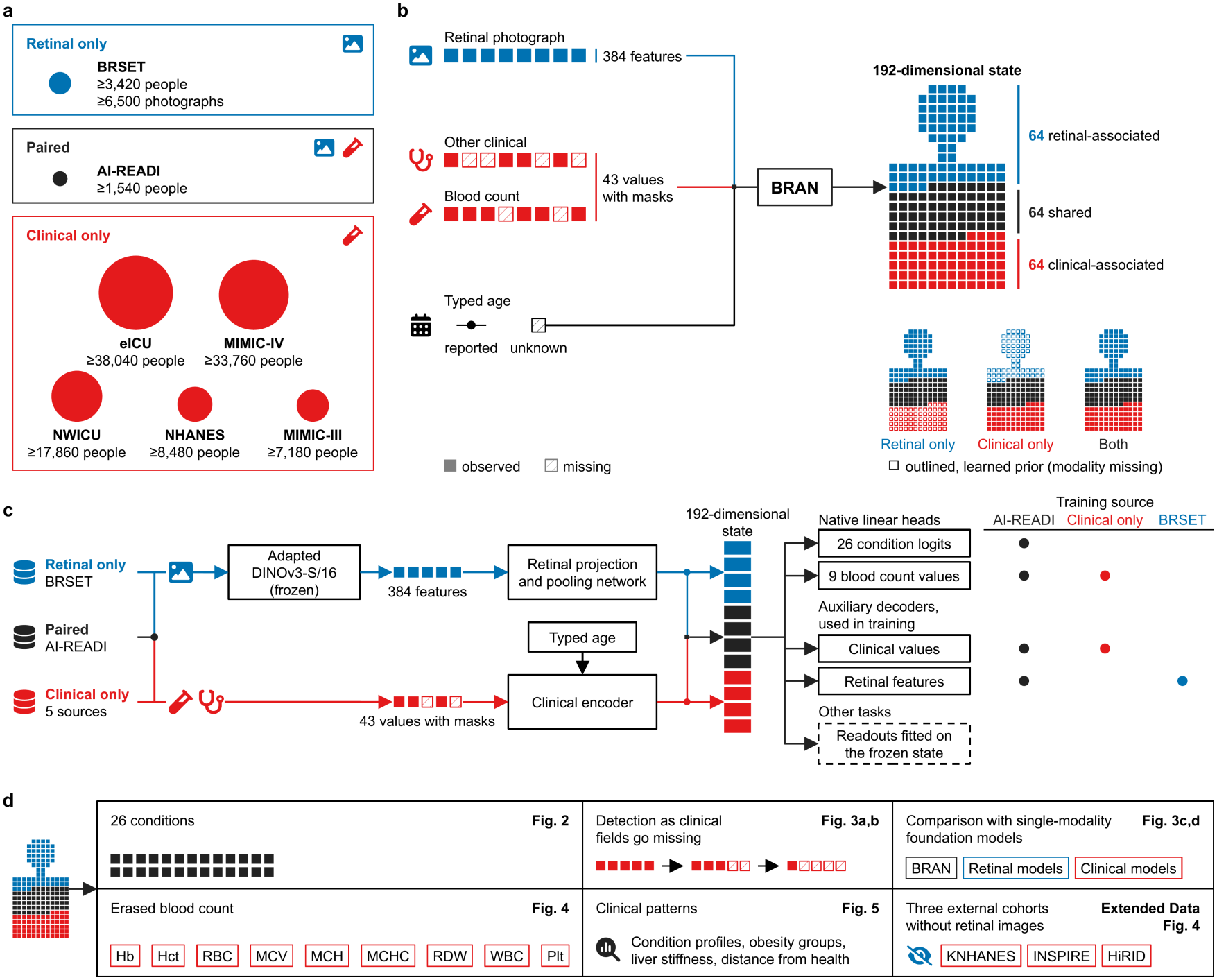
Design of BRAN. **a**, Training sources grouped by their data type. Circle area is proportional to the lower bound on the number of people each source contributed to the final training stage in the training split of the first outer fold, so AI-READI excludes the participants held out in that fold. **b**, Inputs for each embedding. Missing inputs are hatched, and a state block whose modality is missing keeps a learned prior (outlined). **c**, Architecture and training objectives of BRAN. The dashed box marks readouts fitted on the frozen state after training. **d**, Analyses in this paper. Hb, hemoglobin. Hct, hematocrit. RBC, red cell count. MCV, mean corpuscular volume. MCH, mean corpuscular hemoglobin. MCHC, mean corpuscular hemoglobin concentration. RDW, red cell distribution width. WBC, white cell count. Plt, platelet count. Icons from Font Awesome Free (CC BY 4.0).

We trained the representation jointly with reconstruction, disease-detection and blood-count objectives (Fig. 1b,c) and then froze the encoder to generate embeddings for reuse. We evaluated disease detection, blood count estimation and patient characterization, using native prediction heads and separately fitted readouts (Fig. 1d and Table 1).

**Table 1.**
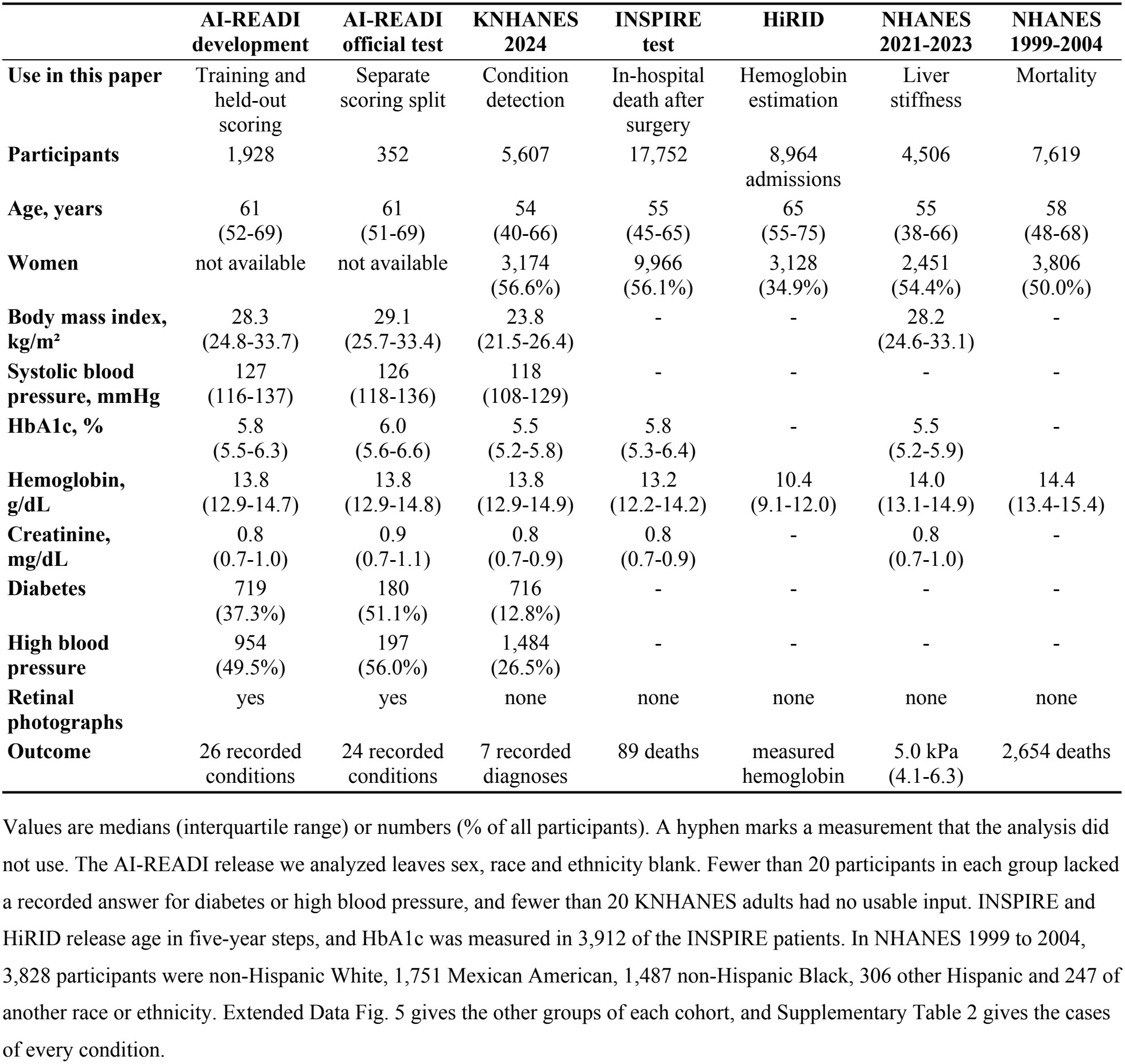
Characteristics of the evaluation cohorts.

|  | **AI-READI development** | **AI-READI official test** | **KNHANES 2024** | **INSPIRE test** | **HiRID** | **NHANES 2021-2023** | **NHANES 1999-2004** |
|---|---|---|---|---|---|---|---|
| **Use in this paper** | Training and held-out scoring | Separate scoring split | Condition detection | In-hospital death after surgery | Hemoglobin estimation | Liver stiffness | Mortality |
| **Participants** | 1,928 | 352 | 5,607 | 17,752 | 8,964 admissions | 4,506 | 7,619 |
| **Age, years** | 61<br>(52-69) | 61<br>(51-69) | 54<br>(40-66) | 55<br>(45-65) | 65<br>(55-75) | 55<br>(38-66) | 58<br>(48-68) |
| **Women** | not available | not available | 3,174<br>(56.6%) | 9,966<br>(56.1%) | 3,128<br>(34.9%) | 2,451<br>(54.4%) | 3,806<br>(50.0%) |
| **Body mass index, kg/m<sup>2</sup>** | 28.3<br>(24.8-33.7) | 29.1<br>(25.7-33.4) | 23.8<br>(21.5-26.4) | - | - | 28.2<br>(24.6-33.1) | - |
| **Systolic blood pressure, mmHg** | 127<br>(116-137) | 126<br>(118-136) | 118<br>(108-129) | - | - | - | - |
| **HbA1c, %** | 5.8<br>(5.5-6.3) | 6.0<br>(5.6-6.6) | 5.5<br>(5.2-5.8) | 5.8<br>(5.3-6.4) | - | 5.5<br>(5.2-5.9) | - |
| **Hemoglobin, g/dL** | 13.8<br>(12.9-14.7) | 13.8<br>(12.9-14.8) | 13.8<br>(12.9-14.9) | 13.2<br>(12.2-14.2) | 10.4<br>(9.1-12.0) | 14.0<br>(13.1-14.9) | 14.4<br>(13.4-15.4) |
| **Creatinine, mg/dL** | 0.8<br>(0.7-1.0) | 0.9<br>(0.7-1.1) | 0.8<br>(0.7-0.9) | 0.8<br>(0.7-0.9) | - | 0.8<br>(0.7-1.0) | - |
| **Diabetes** | 719<br>(37.3%) | 180<br>(51.1%) | 716<br>(12.8%) | - | - | - | - |
| **High blood pressure** | 954<br>(49.5%) | 197<br>(56.0%) | 1,484<br>(26.5%) | - | - | - | - |
| **Retinal photographs** | yes | yes | none | none | none | none | none |
| **Outcome** | 26 recorded conditions | 24 recorded conditions | 7 recorded diagnoses | 89 deaths | measured hemoglobin | 5.0 kPa<br>(4.1-6.3) | 2,654 deaths |

Values are medians (interquartile range) or numbers (% of all participants). A hyphen marks a measurement that the analysis did not use. The AI-READI release we analyzed leaves sex, race and ethnicity blank. Fewer than 20 participants in each group lacked a recorded answer for diabetes or high blood pressure, and fewer than 20 KNHANES adults had no usable input. INSPIRE and HiRID release age in five-year steps, and HbA1c was measured in 3,912 of the INSPIRE patients. In NHANES 1999 to 2004, 3,828 participants were non-Hispanic White, 1,751 Mexican American, 1,487 non-Hispanic Black, 306 other Hispanic and 247 of another race or ethnicity. Extended Data Fig. 5 gives the other groups of each cohort, and Supplementary Table 2 gives the cases of every condition.

### Retinal and blood information provide complementary signals for disease detection

We evaluated BRAN’s detection of 26 self-reported conditions in 1,928 AI-READI participants using five-fold cross-validation (Fig. 2a,b). With both modalities available, the native prediction heads achieved a macro area under the receiver operating characteristic curve (AUROC) of 0.703 (95% CI 0.693 to 0.712), compared with 0.633 using retinal input and 0.687 using blood and clinical inputs. Adding retinal information to blood and clinical measurements increased macro AUROC by 0.016 (paired 95% CI 0.010 to 0.021), whereas adding blood and clinical measurements to retinal input increased it by 0.070 (0.062 to 0.077, Extended Data Fig. 1b). Against a logistic model on raw clinical values with age, the gain from BRAN’s native heads was 0.011 (95% CI 0.004 to 0.018).

**Figure 2.**
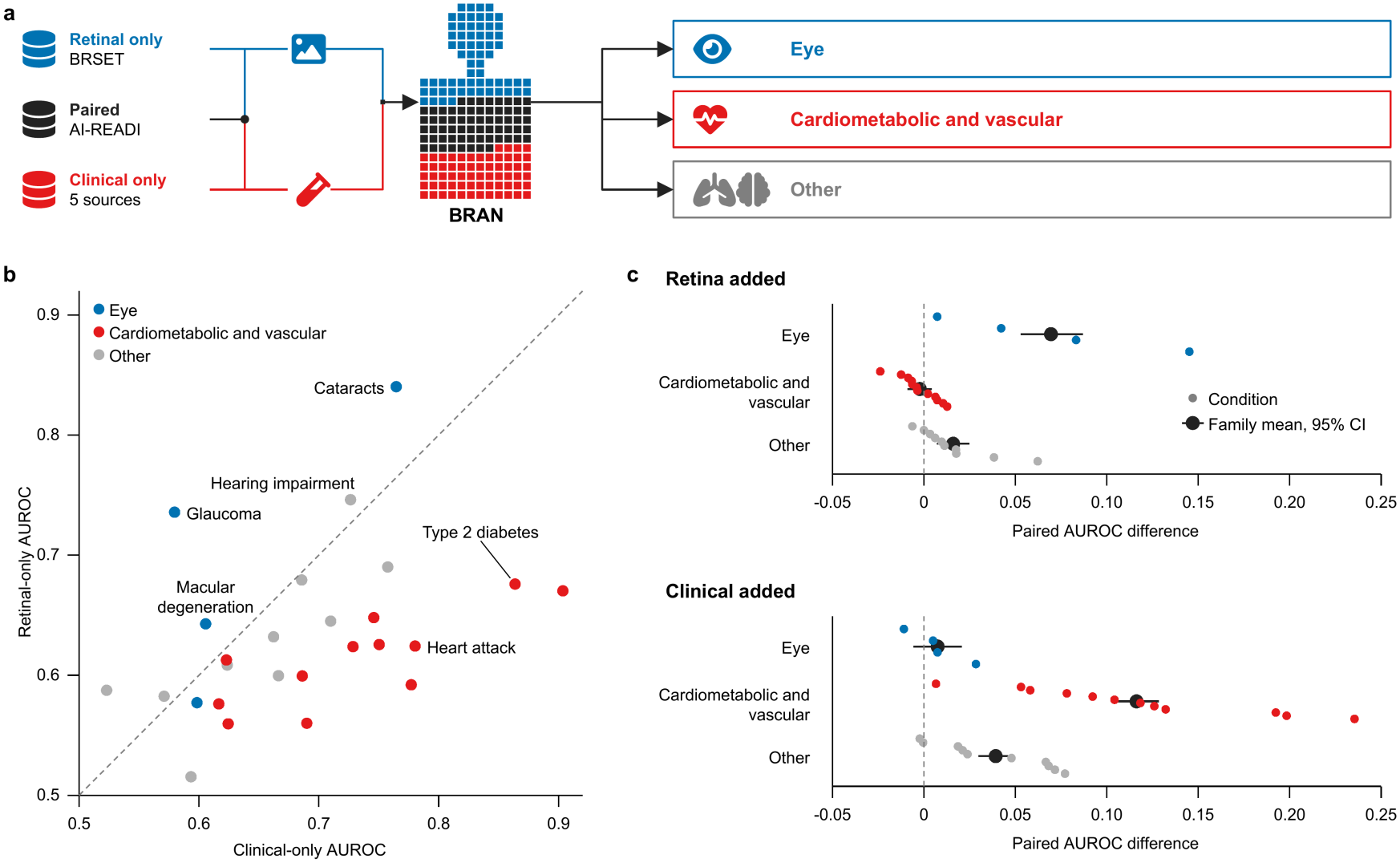
Condition detection and what each modality adds. **a**, Training sources and condition families. **b**, Retinal-only against clinical-only AUROC for 26 self-reported conditions in 1,928 AI-READI development participants (five-fold cross-validation). Dashed line, equal AUROC. **c**, Change in AUROC from adding the retina or clinical data. Small points are conditions and large points family means with 95% CIs. AUROC, area under the receiver operating characteristic curve. Icons from Font Awesome Free (CC BY 4.0).

To locate each modality’s contribution, we withheld retinal or blood and clinical inputs from the trained model post hoc, without retraining and with age always available. Retinal information contributed most to ocular conditions, increasing AUROC over blood and clinical inputs by 0.145 for glaucoma and 0.083 for cataracts (Fig. 2c), and it also raised AUROC for hearing impairment (0.038) and digestive problems (0.062). Blood and clinical measurements contributed more to cardiometabolic and vascular conditions, for which retinal information added little on average except in type 2 diabetes (0.011, nominal 95% CI 0.004 to 0.018). Adding retinal input lowered discrimination for self-reported heart attack (difference -0.024, nominal 95% CI -0.045 to -0.005).

In a post hoc check under a protocol written before its results were seen (Methods), BRAN’s retinal-only AUROCs for osteoporosis and hearing impairment (0.690 and 0.744, pooled over held-out folds among participants with recorded age) fell below those of age alone (0.712 and 0.761). Adding BRAN’s retinal score to logistic models containing age and age squared still raised AUROC for type 2 diabetes (0.1351, 95% CI 0.1061 to 0.1665) and hearing impairment (0.0121, 0.0005 to 0.0237), also when indicators for clinical site were added. For osteoporosis the gain was 0.0072, with an interval that included zero (-0.0042 to 0.0183).

### BRAN retains disease detection as clinical fields are removed

We tested BRAN’s ability to work with missing data by removing 25%, 50% or 75% of clinical fields, all retinal input, or all clinical physiological measurements, keeping age and the remaining observations. At every level of clinical-field removal, BRAN had the highest macro AUROC point estimate among the five evaluated methods, with paired intervals above zero against gradient boosting and logistic regression with median or chained-equation imputation (Fig. 3a). Even with 75% of clinical fields withheld, macro AUROC remained 0.667 (95% CI 0.657 to 0.676), against 0.703 with all inputs. Late fusion, which averages separate clinical and retinal logistic models, was the closest comparator, and BRAN’s paired interval against it lay above zero at 50% removal and included zero with all inputs and at 25% and 75%. With the retina removed, BRAN performed at the same level as gradient boosting and both imputation baselines, with paired intervals including zero, and late fusion led BRAN (paired difference -0.012, 95% CI -0.016 to -0.007). With all clinical measurements removed, BRAN exceeded all four comparators by 0.008 to 0.027, with every paired interval above zero.

**Figure 3.**
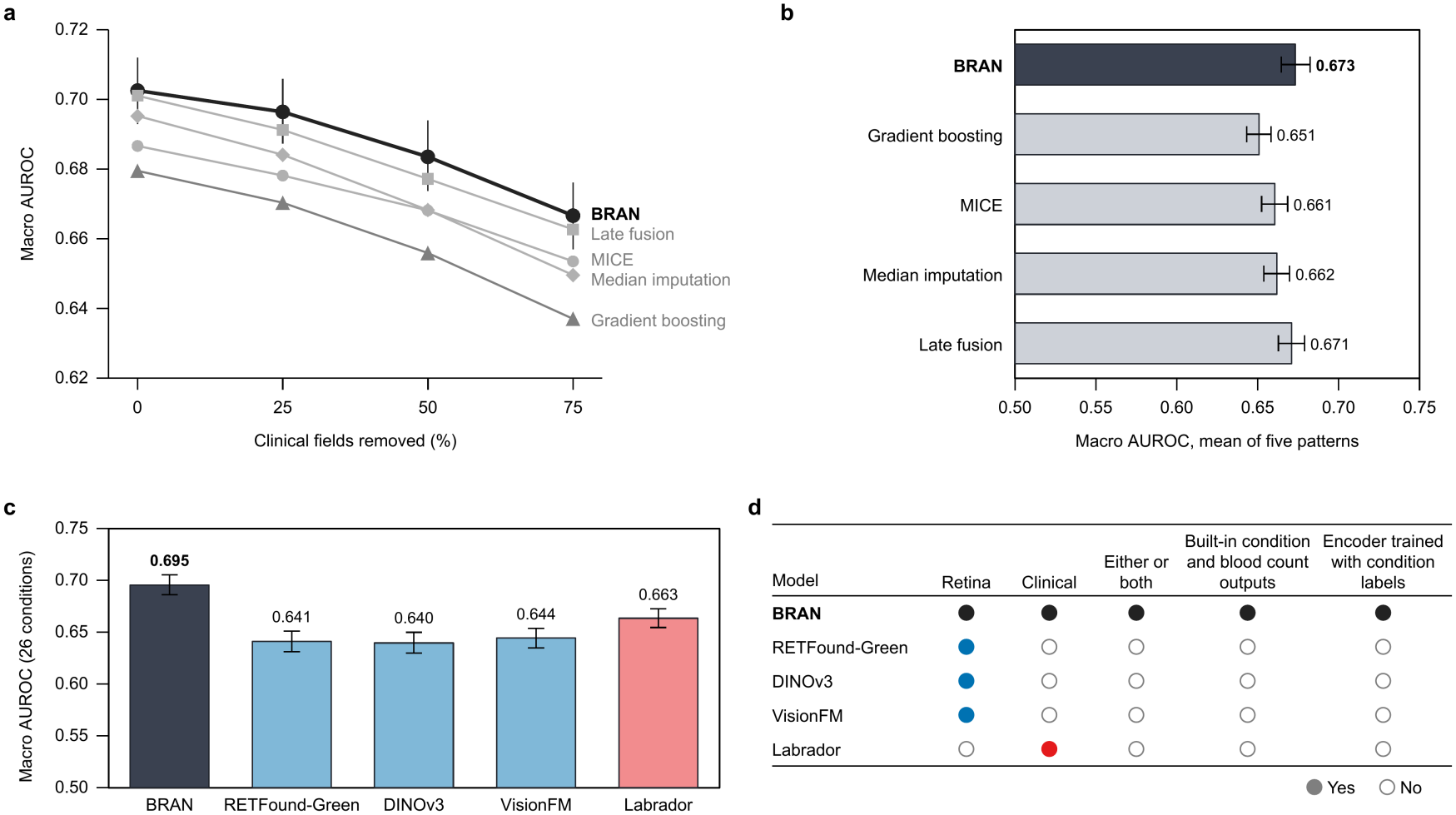
Detection with missing clinical fields and comparison with foundation models. **a**, Macro AUROC over 26 self-reported conditions in 1,928 AI-READI development participants as clinical fields are removed at random, for BRAN and four comparators. **b**, Macro AUROC averaged over five patterns of missing data (Methods). Gradient boosting was the prespecified comparator. Paired differences with gradient boosting and late fusion are in Extended Data Fig. 2. **c**, Macro AUROC of a logistic readout on the BRAN embedding and on four single-modality foundation models, with age added to each foundation-model readout (BRAN receives age through its encoder). Blue, retinal models. Red, clinical model. **d**, Inputs and training of each model. Error bars, 95% CIs (in a, for BRAN only). MICE, multiple imputation by chained equations.

Across the five patterns, weighted equally, BRAN exceeded gradient boosting, the prespecified primary comparator, by 0.022 AUROC (paired 95% CI 0.016 to 0.029, Fig. 3b and Extended Data Fig. 2). Late fusion performed similarly to BRAN on this average (difference 0.002, 95% CI -0.003 to 0.007).

### BRAN embeddings exceed single-modality foundation-model readouts

We compared frozen BRAN embeddings with representations from RETFound-Green,^25^ VisionFM^9^ and DINOv3^26^ using retinal photographs, and Labrador^27^ using clinical measurements (Fig. 3c,d). All models received age and were scored with the same logistic readout, penalty tuning, folds and condition definitions. In the development cohort, the combined BRAN embedding achieved a macro AUROC of 0.695 (95% CI 0.686 to 0.705), compared with 0.640 to 0.663 for the four foundation models (Fig. 3c), and each paired gain had an interval above zero, from 0.032 (95% CI 0.022 to 0.042) over Labrador (Extended Data Fig. 2) to 0.056 (0.047 to 0.065) over DINOv3. BRAN’s encoder was trained with these condition labels, which the foundation models never received. Raw clinical values with age, which pass through no label-trained encoder, scored 0.691, within 0.004 of the BRAN embedding (paired 95% CI -0.004 to 0.012, Extended Data Figs. 1c and 2). With only the retina and age, all three image models scored above BRAN’s retinal-only embedding, by 0.016 to 0.021 with every paired interval excluding zero (Extended Data Fig. 2). In eye conditions, the three image models given the retina and age scored higher than the BRAN embedding (0.717 to 0.719 against 0.703, Extended Data Fig. 1c).

To test whether BRAN’s lead came from combining modalities, we built new prediction models from the foundation models’ features, adding clinical measurements to each retinal model and clinical measurements with BRAN retinal features to Labrador. These combined models achieved macro AUROCs of 0.692 with RETFound-Green, 0.691 with DINOv3 and 0.694 with Labrador and BRAN retinal features. The model combining all 3,072 VisionFM features with clinical measurements scored 0.668, below BRAN (difference 0.027, 95% CI 0.018 to 0.036). The RETFound-Green, DINOv3 and Labrador combined models with all features performed at the same level as the BRAN embedding, indicating that multimodality is important for BRAN’s improvement.

In a paired comparison added after the foundation-model benchmark, BRAN’s native heads (0.703) exceeded raw clinical values with age and all four full-feature combined models in the development cohort by 0.008 to 0.035, with every paired interval above zero, also after Bonferroni adjustment. On the previously accessed official AI-READI test split, the native heads scored 0.713 (95% CI 0.693 to 0.733) over 24 conditions and exceeded the full-feature VisionFM combination, with paired intervals including zero for raw clinical values and the other combined models.

### BRAN estimates an erased complete blood count

In 1,881 AI-READI participants with all nine complete blood count (CBC) values and retinal images, we erased these values and their observation flags before encoding, and BRAN’s native completion head estimated the panel from the remaining clinical measurements, retinal information and age (Fig. 4a).

**Figure 4.**
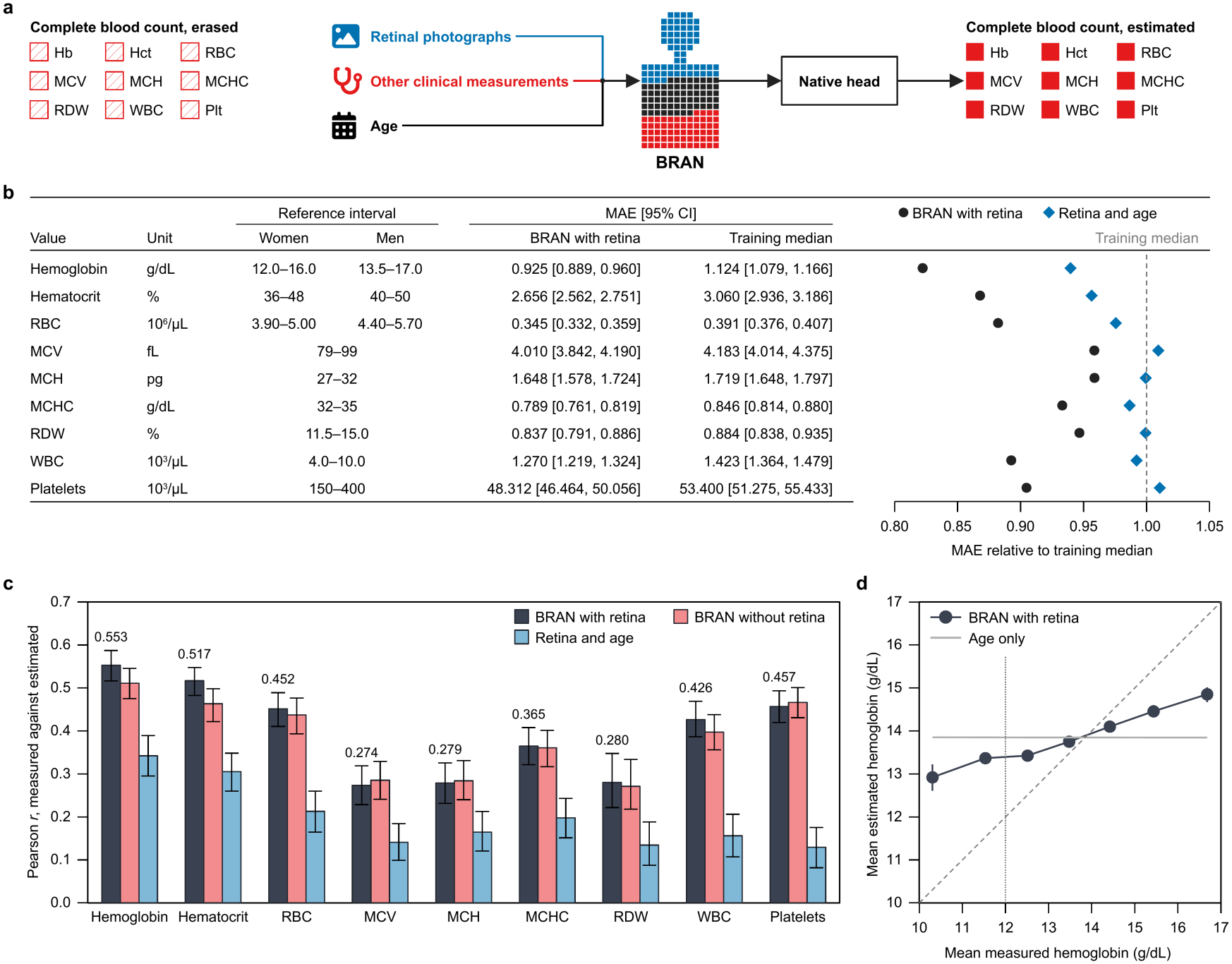
Estimating an erased complete blood count. **a**, All nine complete blood count (CBC) values were erased before encoding and estimated from retinal photographs, other clinical measurements and age. **b**, Mean absolute error (MAE) in 1,881 AI-READI development participants with a complete CBC and retinal images, beside illustrative adult reference intervals (Michigan Medicine MLabs, Sysmex XN). Right, MAE relative to training-median imputation. **c**, Pearson correlation between measured and estimated values. **d**, Mean estimated against mean measured hemoglobin by band of the measured value. Retina and age, BRAN given only retinal photographs and age. BRAN without retina, BRAN given the other clinical measurements and age. Age only, a model given age alone. In d, the dashed line marks equal values and the dotted line 12 g/dL. Error bars, 95% CIs. Abbreviations as in Fig. 1. Icons from Font Awesome Free (CC BY 4.0).

Mean absolute error (MAE) was 0.925 g/dL for hemoglobin (95% CI 0.889 to 0.960), and MAE point estimates were lower than training-median imputation for all nine measurements (Fig. 4b and Extended Data Fig. 3a). Correlations between estimated and measured values ranged from r = 0.274 for mean corpuscular volume to 0.553 for hemoglobin (Fig. 4c). Mean estimates rose across seven bands of measured hemoglobin, whereas an age-only model gave 13.847 to 13.851 g/dL in every band (Fig. 4d). Estimates were pulled toward the middle of the range and overestimated the lowest band by 2.614 g/dL (95% CI 2.299 to 2.915).

Adding retinal information reduced error for hemoglobin, hematocrit and white cell count and raised it for platelets, and the other five measurements had the same level of error with and without the retina. For hemoglobin, the reduction was 0.039 g/dL in development data (95% CI 0.019 to 0.059). On the official test split, it was 0.0615 g/dL for the primary five-fold ensemble (0.0275 to 0.0979) and 0.0343 g/dL for the single deployed model, a sensitivity analysis, with an interval including zero (-0.0055 to 0.0755). The prespecified referral contrast, the net benefit of adding the retina at a 0.10 risk threshold for hemoglobin below 12 g/dL, was 0.007 (95% CI 0.001 to 0.014) in development data, but on the official test split adding the retina lowered net benefit for the prespecified single deployed model (-0.0143, -0.0304 to -0.0003), and the descriptive five-fold mean was 0.0078 (-0.0069 to 0.0238).

### Exploratory analyses link frozen BRAN embeddings to liver stiffness and mortality

We used frozen BRAN embeddings for four exploratory clinical questions. First, we examined how 25 self-reported conditions were related under clinical-only, retinal-only and combined inputs (Fig. 5a and Methods). Among 300 evaluable condition pairs, osteoporosis and cataracts were the only pair whose similarity changed beyond the simultaneous band after retinal information was added. Their cosine similarity fell from 0.741 to 0.370, a paired change of -0.370 (simultaneous 95% confidence band -0.731 to -0.010). Adding the retina therefore moved apart two condition profiles that looked alike in the clinical measurements.

**Figure 5.**
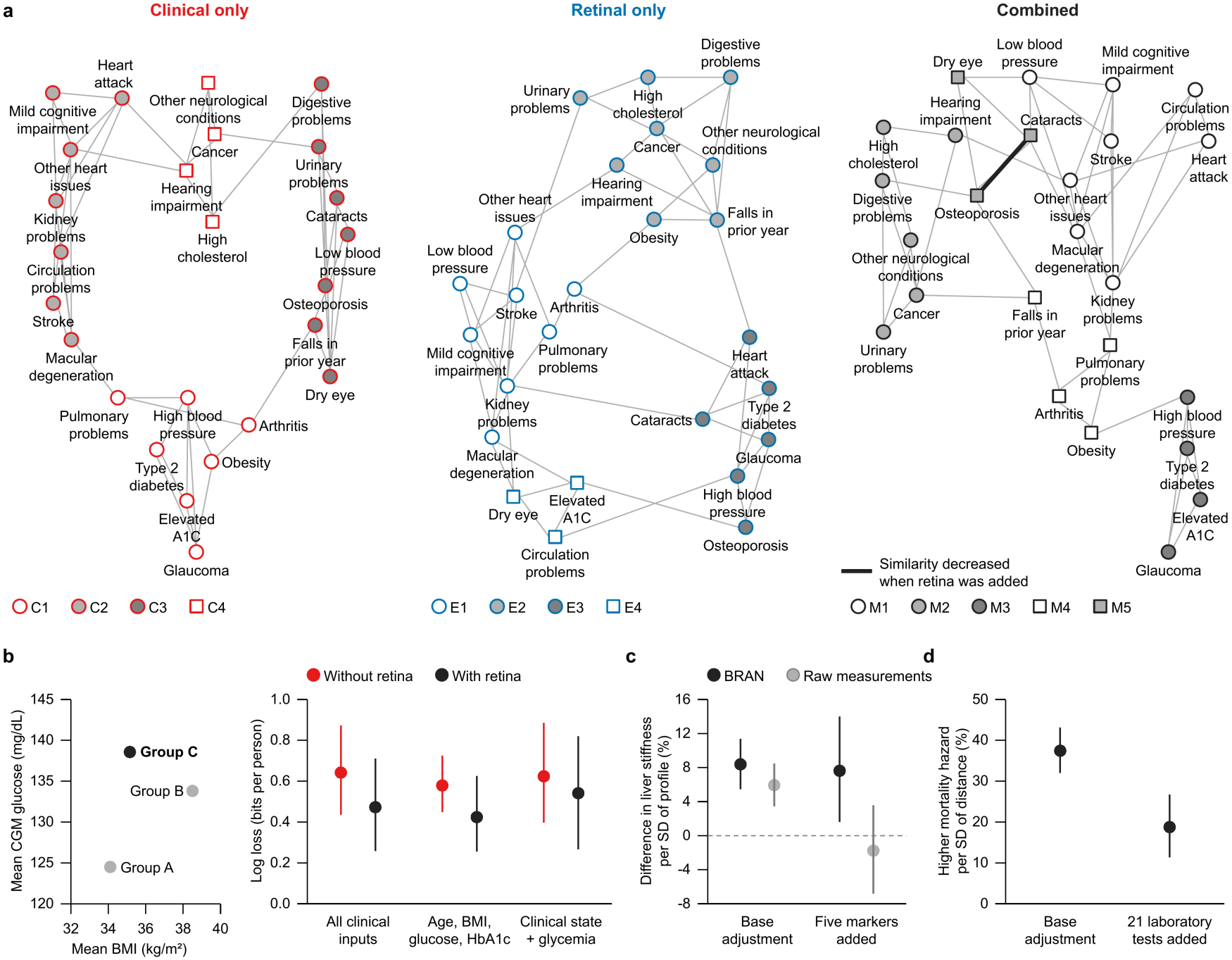
Clinical patterns in the BRAN embedding. **a**, Condition profiles in AI-READI development participants under clinical-only, retinal-only and combined inputs, each linked to its three most similar profiles. Node positions carry no effect size. C, E and M number the communities of the clinical-only, retinal-only and combined networks. The heavy line marks osteoporosis and cataracts, the only pair whose similarity clearly changed when the retina was added. **b**, Exploratory groups among participants with obesity (left) and recovery of group C membership with and without the retina (right, lower is better), with 95% CIs from a paired bootstrap. Group C (dark) is the intermediate-BMI group with the highest mean glucose. **c**, Percent difference in liver stiffness per SD of a clinical-only BRAN or raw-measurement profile learned in NHANES 2017 to 2018 and tested in 4,506 participants surveyed in 2021 to 2023, and with platelet count, albumin, bilirubin, ALT and AST added in a post hoc analysis of 4,399, with 98.75% CIs. The paired change in the log-stiffness coefficient was -0.008 for the BRAN profile (98.75% CI -0.060 to 0.043, Holm-adjusted P = 0.71) and -0.083 for the raw profile (-0.131 to -0.036, Holm-adjusted P = 0.00067). **d**, Percent higher all-cause mortality hazard per SD of distance from a healthy reference in the clinical BRAN embedding, NHANES 1999 to 2004, with 95% CIs, before and after adding 21 laboratory measurements to the adjustment for age, sex, race and ethnicity, smoking, education and poverty income ratio. Raw laboratory distance (HR 1.383, 95% CI 1.320 to 1.450) is not drawn. ALT, alanine aminotransferase. AST, aspartate aminotransferase. BMI, body mass index. CGM, continuous glucose monitoring. HR, hazard ratio. SD, standard deviation.

Second, we asked whether BRAN finds glycemic variation among participants with obesity that BMI does not explain (Fig. 5b). Groups were built from embeddings that received glucose and HbA1c but not BMI or vital signs. The group with intermediate mean BMI had the highest mean continuous glucose monitoring value, 138.58 mg/dL at a BMI of 35.16 kg/m², compared with 133.82 mg/dL in the group with the highest BMI, 38.50 kg/m². Adding retinal information appeared to improve recovery of the intermediate-BMI group, lowering log loss by 0.170 bits per person relative to raw clinical values, the prespecified primary comparison (95% CI -0.053 to 0.391), and by 0.155 bits relative to age, BMI, glucose and HbA1c (-0.028 to 0.330), with both intervals extending slightly below zero. Because the groups were built from embeddings that also received the retina, this comparison partly favors the retina by construction. These groups are hypotheses about glycemic heterogeneity within obesity for larger cohorts to test.

Third, we tested whether a profile derived from clinical-only BRAN embeddings was associated with liver stiffness beyond conventional measurements (Fig. 5c). The profile was learned in NHANES 2017 to 2018 and tested, with its direction fixed, in 4,506 different participants surveyed from 2021 to 2023. Each discovery standard deviation (SD) of the profile corresponded to 8.38% higher geometric mean liver stiffness (conditional 98.75% CI 5.45 to 11.40%, Holm-adjusted P = 2.1 × 10^-6^), after adjustment for age, sex, BMI, HbA1c, creatinine, measurement availability, probe type and controlled attenuation parameter. A matched raw-measurement profile was also associated with stiffness (5.94%, 3.44 to 8.50%), although the differently scaled profiles were not compared directly. Associations with albuminuria, the other outcome of the four-test family, were inconclusive for both profiles. This analysis followed 23 earlier exploratory NHANES analyses of BRAN-derived profiles (Methods and Supplementary Table 5). In a post hoc analysis of 4,399 participants, adding platelet count, albumin, bilirubin, ALT and AST changed the BRAN association from 8.53% to 7.63% (1.60 to 14.02%, Holm-adjusted P = 0.0076) and the raw-profile association from 6.76% to -1.76% (-6.84 to 3.59%). The raw association fell clearly, whereas the paired change for BRAN included zero (Fig. 5c). This suggests that the BRAN profile captured liver stiffness variation beyond these five markers.

Finally, we examined whether distance from a healthy reference in BRAN’s clinical embedding space was associated with subsequent all-cause mortality (Fig. 5d). In NHANES 1999 to 2004 participants aged 40 to 79 years (7,619 people and 2,654 deaths), the hazard ratio (HR) per SD of distance was 1.374 (95% CI 1.320 to 1.432) after adjustment for demographic and socioeconomic factors and smoking, and the association persisted after adding 21 laboratory measurements (HR 1.188, 1.113 to 1.267). Raw laboratory distance was also associated with mortality (HR 1.383), and in the 2009 to 2018 discovery cycles it had the higher hazard ratio (1.672 against 1.594, without a paired test). Injury mortality, a negative control, showed no clear association (HR 0.962, 0.700 to 1.323). In a model containing both distances, both were associated with mortality (BRAN distance, HR 1.248, 1.138 to 1.369, and raw distance, HR 1.122, 1.013 to 1.244), supporting mortality-related information in the embedding beyond raw laboratory distance in this cohort.

### Frozen BRAN embeddings in external cohorts without retinal images

We tested BRAN in three external cohorts not used at any stage of training (Table 1 and Extended Data Figs. 4 and 5). These were KNHANES,^28^ a Korean national health survey, INSPIRE,^29^ a cohort of surgical patients, and HiRID,^30^ a cohort of intensive care patients. In each cohort we applied BRAN’s native heads directly or fitted a readout on the frozen representation, with raw-feature comparators fitted on the same data.

In KNHANES (Extended Data Fig. 4b), we fitted readouts on adults surveyed in 2022 and 2023 and tested them on adults surveyed in 2024, using 17 clinical inputs and age. Across seven self-reported diagnoses, macro AUROC averaged over three missingness patterns (Methods) was 0.731 (95% CI 0.720 to 0.741). BRAN met the prespecified noninferiority criterion against mask-trained gradient boosting (difference 0.009, 95% CI 0.001 to 0.018, margin -0.010), with the whole interval above zero, and performed similarly to logistic regression (difference 0.000, 95% CI -0.005 to 0.006). For hemoglobin, a readout on the frozen representation had 0.040 g/dL higher error than gradient boosting on raw inputs (95% CI 0.029 to 0.051).

In INSPIRE, a readout combining the frozen representation with surgical context predicted postoperative hospital mortality with an AUROC of 0.942 (95% CI 0.917 to 0.964). It performed similarly to raw blood measurements with context, the prespecified primary comparator (AUROC 0.930, difference 0.013, family-adjusted 95% CI -0.002 to 0.030, Extended Data Fig. 4c), and scored 0.073 above context alone (0.869, family-adjusted 95% CI 0.034 to 0.116).

In HiRID (Extended Data Fig. 4d), BRAN’s hemoglobin head was applied with no local fitting, using up to seven routine chemistry values without age or blood counts. It estimated hemoglobin with an MAE of 2.619 g/dL and overestimated it by 2.31 g/dL on average, and its nominal 90% intervals, calibrated in AI-READI, covered 40.6% of measured values (95% CI 39.5 to 41.6%). In a separate study that fitted readouts locally and scored held-out admissions, BRAN embeddings and raw measurements gave similar errors (MAE 1.633 and 1.634 g/dL, difference -0.001, 95% CI -0.007 to 0.004), and a constant local median gave 1.640 g/dL.

## Discussion

Over the course of a patient’s diagnosis and treatment, tests are ordered selectively, collected by different specialties and weighed against cost, availability and indication uncertainty. This has resulted in patient data incompleteness, which has constrained most medical AI to single-modality models that require complete inputs, leaving the relationships between measurement types largely unexploited. BRAN demonstrates that a unified patient representation can be learned under random measurement dropout, and that the resulting embeddings support disease detection, measurement imputation and clinical characterization even when entire modalities are absent.

Our main result is that a multimodal patient representation holds up under substantial missing data. With retinal and blood inputs, BRAN detected 26 conditions with a macro AUROC of 0.703 (Fig. 3a) and, in paired comparisons in development data, exceeded raw clinical values with age and all four full-feature combined models by 0.008 to 0.035. On the official test split it scored 0.713 over 24 conditions, exceeded the full-feature VisionFM combination and performed similarly to the others. A logistic readout on the frozen BRAN embedding exceeded every single-modality foundation model we tested (Fig. 3c), as did raw clinical values with age (Extended Data Figs. 1c and 2). Performance also held when inputs went missing. With 75% of clinical fields removed, macro AUROC fell only from 0.703 to 0.667, still above gradient boosting, chained-equation imputation and median imputation trained with the same missingness patterns, and averaged over the five missingness patterns, BRAN exceeded the prespecified gradient-boosting comparator by 0.022 (Fig. 3a,b). Late fusion of separate clinical and retinal logistic models performed at the same level as BRAN on this average (Extended Data Fig. 2) and led BRAN when the retina was removed.

BRAN transferred to external cohorts when a readout was fitted locally. Without retinal images, the frozen representation matched or exceeded raw-measurement baselines for disease detection in KNHANES (Extended Data Fig. 4b) and for postoperative mortality in INSPIRE (Extended Data Fig. 4c), although a KNHANES hemoglobin readout on it was less accurate than gradient boosting on raw inputs, and its hemoglobin head applied directly in HiRID overestimated hemoglobin by 2.31 g/dL (Extended Data Fig. 4d). Additionally, BRAN embeddings yielded a clinical profile associated with liver stiffness in NHANES after adjustment for conventional risk factors, as was a matched raw-measurement profile, and the BRAN association held after post hoc adjustment for platelet count, albumin, bilirubin, ALT and AST (Fig. 5c). BRAN embeddings were also associated with all-cause mortality over a median follow-up of 200 months, including after controlling for 21 laboratory values (Fig. 5d) and in a model that also contained raw laboratory distance. Together, these results suggest that training through dropout produces representations that remain useful when measurements are missing and perform comparably to models fitted on the observed measurements.

Dissecting the modality contributions shows why BRAN outperforms single-modality foundation models. None of the 11 combined models, new prediction models that joined one foundation model’s features with the complementary data source, outperformed the BRAN embedding in a paired comparison. Six, including all three reduced to 64 principal components, performed at the same level as BRAN, with paired intervals including zero, and BRAN led the other five, with intervals excluding zero (Extended Data Figs. 1a and 2). Individual modalities sufficed for some conditions, such as blood for cardiometabolic disease and the retina for glaucoma and cataracts (Fig. 2b,c). A logistic readout of the combined embedding did not exceed one of the clinical-only embedding (0.695 against 0.696, Extended Data Fig. 1a), but BRAN’s native heads gained 0.016 from adding the retina and 0.070 from adding clinical inputs, scoring higher with both modalities than with either alone (Extended Data Fig. 1b).

Beyond disease detection, BRAN also imputes missing measurements from the same representation, which could help it integrate into existing clinical workflows. After erasing all nine complete blood count values, the model estimated every measurement with a lower point estimate of mean absolute error than training-median imputation, drawing on the remaining clinical observations and retinal photographs (Fig. 4b). Adding retinal input further reduced hemoglobin error in development data (Extended Data Fig. 3) and on the official test split for the primary five-fold ensemble, consistent with prior evidence that fundus photographs encode hemoglobin-related physiology.^2^ The correlations are moderate, the estimates were pulled toward the middle of the measured range (Fig. 4d), and the experiment removes observed values rather than reproducing natural missingness, so these estimates do not replace laboratory assays. On the official test split, adding the retina lowered referral net benefit for the prespecified model, so any role in prioritizing tests remains to be shown.

This study has several limitations. Although we evaluated BRAN across independent datasets, external validation primarily examined its clinical representation rather than the combined retina-clinical representation, which was developed using AI-READI. Disease detection was evaluated using cross-sectional, self-reported conditions rather than incident clinical outcomes, and six of the 26 conditions may be defined from measurements that BRAN receives. Sex was unavailable in the AI-READI release, so sex-specific performance could not be assessed in that cohort and retinal gains for sex-dependent measurements and conditions, such as hemoglobin and osteoporosis, may partly reflect sex, which can be predicted from retinal photographs.^1^ Some analyses also used datasets included in encoder training, and the final training setup was chosen after trying several variants in the same AI-READI folds, so development estimates may be optimistic. BRAN’s encoder was trained with the AI-READI condition labels, which the comparison foundation models never received, although raw clinical values with age, which pass through no label-trained encoder, also exceeded those models. Blood count estimates from the retina and age alone did not consistently improve on an age-only reference. Future work will focus on validating multimodal performance in independent cohorts with paired retinal and blood measurements, including UK Biobank, and assessing longitudinal disease prediction and clinical outcomes.

BRAN establishes that unified multimodal learning under measurement dropout is feasible and offers a practical path toward medical AI that works with incomplete clinical data. We built BRAN as a proof of concept using only blood, retinal and clinical observations, but the same conditional-prior mechanism could accommodate other modalities, such as genomics or continuous glucose, given partially paired training data. Realizing a broader patient representation will require prospective validation with paired multimodal measurements, longitudinal outcome assessment and evidence that improved representations translate to improved clinical decisions.

## Methods

### Study populations and data sources

AI-READI is a cross-sectional study of adults with and without type 2 diabetes that collected retinal imaging, blood tests and other clinical measurements at a study visit.^17,18^ It supplied the paired development population, which we divided into five participant-disjoint outer folds, and the condition analyses included 1,928 participants. The official AI-READI test split had been accessed during model development, so we report it separately. Of its 352 participants, at least 340 had the inputs for every setting and entered its detection analyses, which covered the 24 of the 26 conditions with at least 20 cases and 20 noncases in that split. Table 1 gives the characteristics of each evaluation cohort, Extended Data Fig. 5 the participants in each analysis and Supplementary Table 2 the cases of each condition.

Six further sources entered training, each contributing only the observations permitted for it. BRSET supplied retinal photographs,^19^ and MIMIC-III, MIMIC-IV, eICU, NWICU and NHANES 2005 to 2008 supplied blood and clinical measurements.^20–24^ No retinal photograph was paired with another person’s clinical record, and no disease label was created for a source that lacked one. Because one person could appear in several sources, counts were not summed across sources.

Three external cohorts without retinal photographs did not contribute to encoder training. KNHANES is a nationally representative Korean health survey,^28^ INSPIRE is a perioperative dataset from Korea^29^ and HiRID is an intensive care dataset from Switzerland (Supplementary Table 3).^30^

### BRAN architecture and training

The clinical input is composed of 43 continuous measurements (Supplementary Table 1). Of these, 33 come from blood tests, including the nine complete blood count (CBC) values, and the others include anthropometric and vital-sign measurements. Each measurement carries an observation flag. Missing, ineligible or non-finite values were set to zero and flagged unobserved. Age enters as seven features that distinguish reported, coarsened, right-censored and unknown age. Each retinal photograph enters as 384 features from a DINOv3-S/16 vision transformer^26^ adapted to retinal photographs, and each participant’s photographs are pooled with learned weights. The adaptation used self-supervised masked latent prediction on 115,273 images, none tagged as AI-READI, from BRSET, ODIR,^31^ JSIEC^32^ and a public Kaggle collection merging the EyePACS,^33^ APTOS and Messidor^34^ datasets.

A multilayer perceptron encodes the clinical values, their flags and age. The encoder produces a 192-dimensional state of three 64-dimensional blocks (shared, retinal-associated and clinical-associated). The shared block draws on both modalities and their presence indicators. Each modality block has a learned prior conditioned on the shared block. The encoder updates this prior when the modality is observed, and otherwise the block keeps it, so a person without retinal photographs still has a retinal-associated block inferred from clinical data. BRAN abstains when neither clinical measurements nor retinal photographs are available, even if age is known.

Two native heads read the posterior mean of the state, a logistic head giving probabilities for 26 conditions and a linear head estimating the nine CBC values. Auxiliary decoders reconstruct clinical measurements and retinal features, not images. Other readouts were fitted separately on the frozen state. Each multilayer perceptron has one hidden layer of 128 units, and the whole model has 478,160 trainable parameters. The final training stage took about 2.5 minutes per fold on a laptop processor (Supplementary Methods).

In each outer fold, BRAN was first fitted to AI-READI training participants, a second stage added typed age and the single-modality sources, and the final stage, used for all results, continued from the second. During training BRAN reconstructed clinical values and retinal features, including values hidden from it, predicted the 26 conditions and estimated hidden blood count values. Each observed clinical field was hidden at random with a probability cycling through 25%, 50% and 75%, so the model learned from incomplete inputs. Single-modality sources contributed only the objectives their data supported, and the retinal encoder stayed frozen (Supplementary Methods).

Detection and completion analyses scored each AI-READI participant with the fold encoder that had not trained on them. Analyses needing one shared embedding used a single encoder, from fold 0 unless stated otherwise. The obesity analysis used fold 4 because its groups were evaluated in the fold-4 participants, whom that encoder had not trained on, and the liver analysis kept the fold-4 encoder of the exploratory NHANES analyses that preceded it. Each of these encoders had trained on most AI-READI participants, so the condition networks and the definition of the obesity groups are not out of sample.

### Disease detection and foundation-model comparisons

The 26 detection targets were self-reported AI-READI conditions with at least 20 cases and 20 noncases across folds. AUROC for each condition was averaged across folds, weighted by evaluable participants, and the macro AUROC gave the 26 conditions equal weight. Conditions were also grouped into eye conditions, cardiometabolic and vascular conditions and the remaining conditions, and family comparisons were Holm adjusted (Supplementary Methods).

We scored the same trained model, without retraining, with both modalities and with either withheld, and age was available in all three settings. For the three conditions detected from the retina alone (hearing impairment, osteoporosis and type 2 diabetes), logistic readouts with age and age squared, with and without the logit of BRAN’s held-out retinal-only probability, were fitted and scored by five-fold cross-validation inside each held-out fold, whose participants the encoder had not seen. Age was scaled in the fitting part, and scores were averaged over 20 random splits. With clinical site indicators added, pooling sites of fewer than 20 participants, the AUROC gains from the retinal score were 0.0120 (0.0010 to 0.0242) for hearing impairment, 0.0080 (-0.0029 to 0.0185) for osteoporosis and 0.0685 (0.0476 to 0.0900) for type 2 diabetes. A first version fitted the readouts on four folds and scored the fifth, so its fitting scores came from encoders that had trained on the scored participants. It gave gains of 0.0153, 0.0118 and 0.1419 without site, all with intervals above zero (Supplementary Methods). Each version had a protocol written before its results were seen. Sex could not be included because the AI-READI release we analyzed leaves sex blank for every participant.

We compared BRAN with four foundation models, each given one modality. RETFound-Green,^25^ VisionFM^9^ and DINOv3^26^ received the retinal photographs and Labrador^27^ the laboratory measurements. Labrador received up to 31 laboratory values, so in the single-modality comparison its readout lacked BMI, blood pressure and the other non-laboratory measurements that BRAN receives. Each frozen representation entered an L2-penalized logistic readout tuned by inner five-fold cross-validation, with age added for every model except BRAN, whose encoder already receives typed age. Combined models added the clinical measurements, their flags and age to each retinal foundation model, and these inputs plus BRAN’s retinal features to Labrador. Other analyses reduced each retinal foundation model’s features to 64 principal components before adding the clinical inputs, or used perceptron readouts for all four combined models. This benchmark repeated an earlier prespecified benchmark that used a fixed logistic penalty. In that benchmark the BRAN embedding (0.675) exceeded the four combined models with all features by 0.034 to 0.060, with one-sided Bonferroni lower bounds above zero, and performed at the same level as raw clinical values with age (difference -0.0089, 95% CI -0.0179 to 0.0001).

BRAN’s encoder and native heads were trained with the AI-READI condition labels, which the foundation models never received. Raw clinical values with age, which pass through no pretrained or label-trained encoder, served as a reference. Six conditions (elevated A1C, high blood pressure, high cholesterol, obesity, prediabetes and type 2 diabetes) may be defined from measurements that BRAN receives as inputs, and without them the native heads still exceeded raw clinical values with age and the full-feature combined models with either readout, and the image models still exceeded BRAN’s retinal-only embedding, each paired interval on the same side of zero as with all 26 conditions.

### Blood-count completion and missing-data experiments

The completion analysis included AI-READI participants with all nine CBC values observed and available retinal photographs, and in the main setting all nine values and their observation flags were erased before encoding and held back for scoring. Other whole-panel settings removed the retina or kept only the retina and age. Erasing measured values differs from natural missingness, because the true value is known only for people who had the test. Extended Data Fig. 3a and 3c to 3e and the panel-hidden rows of Extended Data Fig. 3b also include participants without retinal photographs, so their error ratios differ slightly from those in Fig. 4b.

For each value we report mean absolute error (MAE), signed bias and Pearson correlation. For hemoglobin we also report interval coverage below 12 g/dL, a research cutoff that is not sex specific. Native intervals were split-conformal 90% intervals, and a separately fitted quantile model received the same correction (Supplementary Methods). References were training-median imputation, ridge regression on the same inputs, with or without 64 retinal principal components, and an age-only model for the retina-and-age setting.

On the official test, the five-fold ensemble was primary for hemoglobin error and the fold-0 model, chosen before scoring, for net benefit. For referral, a logistic model fitted on the other four folds converted estimated hemoglobin into the probability of a measured value below 12 g/dL, with a normal-residual model as a sensitivity analysis. These risk maps were not fully nested, because the other folds’ estimates came from models trained on the held-out fold. Net benefit was computed at thresholds from 0.05 to 0.50, and the prespecified primary contrast was the difference with and without the retina at 0.10. A second primary contrast, retina and age against age alone, could not be released at that threshold under the disclosure rule (Statistical analysis). To test downstream use (Extended Data Fig. 3d,e), logistic classifiers for 25 conditions, excluding elevated A1C, were trained on measured CBC values and applied unchanged to held-out participants with estimated values, against a classifier without CBC input.

For detection with incomplete inputs, we removed 25%, 50% or 75% of clinical fields at random, the retina or all clinical measurements, with age retained. Four comparators were fitted on each outer training fold with BRAN’s random training masks and scored on the same held-out participants and masks. They were histogram gradient boosting,^35^ which handles missing values natively, logistic regression with missingness indicators after multiple imputation by chained equations^36^ (IterativeImputer in scikit-learn) or median imputation, and late fusion, which averaged clinical and retinal logistic readouts over the modalities present. Gradient boosting received the clinical values, their flags, age, 64 retinal principal components and a retina flag, with fixed settings and no tuning (Supplementary Methods). The prespecified primary contrast was BRAN minus gradient boosting in macro AUROC averaged over the five removal patterns, and the other contrasts are descriptive. Because removal was random at the training rates, the test measures robustness to random removal, not natural missingness.

### Clinical characterization

Under clinical, retinal or combined inputs, each with age, we regressed the centered fold-0 state of previously exposed AI-READI development participants jointly on 25 condition indicators, age, age squared, clinical site and clinical field availability. Each condition’s coefficient vector is its profile, and similarity is the cosine between profiles. A profile required at least 100 people, 20 cases and 20 noncases. AI-READI records prediabetes only for people without type 2 diabetes, so prediabetes was left out, and at least 1,780 participants with the other 25 conditions recorded entered. An earlier version kept prediabetes and therefore held no one with type 2 diabetes (Supplementary Table 6). In each setting we linked every profile to its three most similar positive-cosine profiles and found communities by greedy modularity. A pair was called changed only when the simultaneous 95% band for its cosine change from clinical to combined inputs, computed over all 300 evaluable pairs from 1,000 participant resamples, excluded zero and its adjusted tail probability was at most 0.05 (Supplementary Methods).

Among the 657 participants with recorded obesity, blood measurements, retinal photographs, exact age, BMI and HbA1c, we grouped fold-4 states from the 33 blood measurements, retinal photographs and age, without BMI or vital signs. Groups were defined with UMAP and K-means with three clusters in participant folds 0 to 2, characterized in fold 3 and evaluated in fold 4. The prespecified stability criterion required at least 18 of 20 resampled refits to succeed and, in both later folds, a median adjusted Rand index of at least 0.75 with a 2.5th percentile of at least 0.50. All 20 refits succeeded, with medians of 0.61 in the characterization fold and 0.66 in the evaluation fold and 2.5th percentiles of 0.32 in both, below this criterion, and a post hoc diagnostic that kept the UMAP layout fixed and refit only the clustering gave 0.95 and 0.94, suggesting that relearning the layout contributed much of the variation. Logistic readouts predicted membership in group C, the group with the highest mean glucose in the characterization fold, against the other two groups from raw clinical values (prespecified primary), glycemic context (age, BMI, glucose and HbA1c) or a clinical-only state with that context, each with and without a retinal-only state, scored by log loss in bits per person in fold 4.

For liver stiffness, we learned a profile from clinical-only fold-4 states in NHANES 2017 to 2018 and tested it, with every parameter fixed, in eligible participants surveyed from August 2021 to August 2023 (Supplementary Methods). In the learning cycle, we fitted a survey-weighted ridge regression of log stiffness on the state, both adjusted for age, sex, BMI, HbA1c, creatinine, laboratory field availability, probe type and controlled attenuation parameter, and built a raw-measurement profile likewise from 43 clinical values and their flags. A spot urine albumin-to-creatinine ratio of at least 30 mg/g was a second outcome, and the BRAN and raw profiles against both outcomes formed a prespecified four-test Holm family. Because the controlled attenuation parameter comes from elastography, this analysis does not test replacing elastography with blood tests. A post hoc analysis added platelet count, albumin, total bilirubin, ALT and AST to the adjustments in 4,399 participants, and the two extended coefficients and their paired changes formed a separate four-position Holm family with 98.75% intervals. Neither cycle was in encoder training, but the 2017 to 2018 laboratory data had entered the mortality discovery analyses. Supplementary Tables 7 and 8 also give the liver and mortality results from an earlier version without ALT and AST.

Before the liver analysis, we had related BRAN-derived profiles to 12 other NHANES outcomes in 23 exploratory analyses, each with a written protocol, and no correction covers the whole series. A post hoc Holm correction across 48 positions in 12 study families covered eight of these analyses, and three of the seven BRAN estimates in them with a Holm-adjusted P value below 0.05 were no longer below 0.05 under it. The liver protocol was fixed before data acquisition, and its Holm correction covers that analysis only (Supplementary Table 5).

For mortality, the exposure was the log Mahalanobis distance, defined beforehand and frozen, of the clinical-only state from the age- and sex-specific mean of healthy KNHANES 2022 adults aged 40 to 79 (Supplementary Methods). The fold-0 state used age and 13 laboratory values. We evaluated the standardized distance in NHANES 1999 to 2004 participants aged 40 to 79 followed through linked death records to 31 December 2019 (median 200 months). These cycles were not in encoder training. Survey-weighted Cox models stratified by cycle adjusted for age, sex, race and ethnicity, smoking, education and poverty income ratio, and an extended model added 21 log-transformed laboratory values and a missing-value indicator. Comparators were a raw laboratory distance and a model with both, and injury mortality was a negative control. The same models were fitted in the NHANES 2009 to 2018 discovery cycles, whose mortality linkage had already been analyzed for other exposures.

### External validation

All external analyses used a frozen encoder without retinal input (Supplementary Table 3).

In KNHANES, the fold-0 encoder received age and 17 mapped clinical inputs, with no blood count or retinal photograph. Readouts were fitted in adults surveyed in 2022 and 2023 and tested under a locked protocol in adults aged 19 to 79 surveyed in 2024. The seven targets were self-reported diagnoses of hypertension, dyslipidemia, diabetes, kidney disease, asthma, atopic dermatitis and allergic rhinitis. Logistic, ridge and gradient-boosting readouts on the BRAN state and raw inputs were trained with random field masks, tuned within outcome-blind folds of primary sampling units (PSUs) and fitted without survey weights. The primary endpoint was survey-weighted macro AUROC averaged over three patterns (the data as recorded, 50% of clinical fields removed and all laboratory values removed). Each diagnosis’s defining measurements (blood pressure, lipids, glucose and HbA1c, or urea nitrogen and creatinine) were erased from its inputs in every pattern. BRAN had to be noninferior to mask-trained gradient boosting (margin -0.010), and logistic regression was a second comparator. Key secondary analyses tested label efficiency with 250 fitting labels and hemoglobin estimation by a ridge readout on the frozen state.

The INSPIRE protocol specified the first eligible operation for each person (Supplementary Methods), preoperative observations, death in the index hospital after surgery as the outcome and person-disjoint fitting, calibration and test sets of 60%, 20% and 20%. Using the fold-0 state, we fitted logistic readouts on typed age and four context variables (sex, ASA class, emergency status and surgical department) alone, with 18 laboratory variables or with the BRAN state, and corrected their intercepts in the calibration set. The test set contained 17,752 people, of whom 89 died, and had been used in earlier analyses. The prespecified primary comparison was BRAN against laboratory values with context, and the secondary comparison with context alone shared its family for interval adjustment.

In HiRID, we applied BRAN’s native hemoglobin head with no local fitting, threshold selection or calibration. The target was the earliest eligible hemoglobin within 24 hours of admission. Inputs were the most recent value, within the six hours before the target, of up to seven chemistry measurements, with blood counts hidden, age unknown and no retina. A separate study kept the encoder fixed and fitted ridge readouts on the state and raw measurements, with split-conformal prediction intervals. It assigned fitting, calibration and evaluation roles by admission, and because HiRID gives each ICU admission a new identifier that cannot be linked to the same person, one person could contribute to several roles. It scored only its evaluation role, whereas the direct study scored every scorable admission, so their errors are not paired. The admissions of both studies had been used in earlier analyses of a previous BRAN version.

## Statistical analysis

No statistical method was used to predetermine sample size, and each analysis included every participant who met its eligibility rules. Fitting, scaling and tuning took place within training folds or fitting sets, with inner cross-validation for hyperparameters. Unless stated otherwise, intervals are 95% percentile intervals from 1,000 bootstrap resamples of participants within folds, conditional on the fitted encoders and readouts. Method differences were computed within resamples on shared participants and masks. Differences were computed before rounding. We call two methods similar, or at the same level, when their paired interval included zero, which does not establish equivalence. To protect small groups, results resting on fewer than 20 people are withheld, and a count that would reveal such a group is given as a lower bound, written “at least” (≥ in figures) (the disclosure rule). HiRID resampled admissions, because the release cannot link repeated admissions of one person. Survey analyses used the survey design, with a stratified PSU bootstrap for KNHANES AUROC and Taylor linearization with PSU clustering for NHANES regression and Cox models, and their intervals treat the learned liver profile and the frozen mortality distance as fixed. P values are two-sided unless labeled one-sided. Prespecified test families were Holm adjusted, except that the foundation-model comparisons used one-sided Bonferroni lower bounds within each comparator family, the two INSPIRE comparisons used Bonferroni-adjusted intervals, and the obesity and completion analyses also report Bonferroni-adjusted intervals. Apart from the prespecified primary contrasts (for example BRAN minus gradient boosting over five missingness patterns, the KNHANES noninferiority test and the INSPIRE comparison with blood tests and context) and these Holm families, intervals are nominal and unadjusted for the many comparisons in this paper. The modality-withholding analysis of Fig. 2, the age check, the extended liver adjustment, the foundation-model comparisons by condition family, the fixed-layout stability check of the obesity groups and the choice of the strongest comparators in Extended Data Fig. 2 were added post hoc. The comparison of BRAN’s native heads with raw clinical values and the combined models, and the retina-only and perceptron comparisons with foundation models, were added after the foundation-model benchmark, under a written protocol that fixed their comparators and adjustment before the paired differences were computed, and the released source data tables keep that protocol’s family labels. Supplementary Methods and Supplementary Table 4 list seeds, family sizes, penalty grids, solver settings and software versions.

## Ethics and consent

We analyzed deidentified data under each provider’s data use agreement or access terms and contacted no participant. AI-READI was approved by the University of Washington review board (STUDY00016228), with reliance agreements at the University of Alabama at Birmingham and University of California San Diego, and all participants gave written informed consent. With consent waived, review boards approved MIMIC-III (Beth Israel Deaconess Medical Center and Massachusetts Institute of Technology), MIMIC-IV (Beth Israel Deaconess Medical Center), NWICU (Beth Israel Deaconess Medical Center, Massachusetts Institute of Technology and Northwestern University), HiRID (Canton of Bern), INSPIRE (Seoul National University Hospital, H-2210-078-1368) and BRSET (Federal University of São Paulo, CAAE 33842220.7.0000.5505). eICU was certified as deidentified by an independent re-identification risk assessment, NHANES was approved by the National Center for Health Statistics Ethics Review Board, and KNHANES is conducted by the Korea Disease Control and Prevention Agency under the National Health Promotion Act with participant consent.

## Data availability

AI-READI, BRSET, MIMIC-III, MIMIC-IV, eICU, NWICU, HiRID and INSPIRE are available to credentialed researchers from their custodians, and NHANES and KNHANES from their national agencies, under each source’s terms. The photographs used to adapt the retinal encoder came from BRSET, ODIR,^31^ JSIEC^32^ and a public Kaggle collection of 92,501 images merged from EyePACS,^33^ APTOS and Messidor,^34^ each available from its provider. We analyzed AI-READI version 3.0.0,^37^ MIMIC-III version 1.4,^38^ MIMIC-IV version 3.1,^39^ eICU version 2.0,^40^ HiRID version 1.1.1,^30,41^ INSPIRE version 1.4.2,^42^ BRSET version 1.0.1,^43^ NWICU version 0.1.0, NHANES III, NHANES cycles 1999 to 2000 through 2017 to 2018 and August 2021 to August 2023 with the NCHS 2019 linked mortality files, and KNHANES 2022 to 2024. AI-READI has since replaced version 3.0.0 with version 4.0.0. The authors do not release participant-level data, retinal images, embeddings or bootstrap draws. Aggregate source data for Figs. 1 to 5, Table 1, Extended Data Figs. 1 to 5 and Supplementary Tables 1, 2 and 5 to 8, with further tables for several results reported only in the text, are available as CSV files in release v1.0.7 of the code repository.

## Code availability

The BRAN code, including the model, training and evaluation code, the analysis code behind the reported results with a map from each figure panel to its source data table and code, the scripts that rebuild and check all ten figures, synthetic examples and tests, is available at https://github.com/ethanwu2011/BRAN under the MIT license. The release for this paper is tagged v1.0.7 (https://github.com/ethanwu2011/BRAN/tree/v1.0.7). Rerunning the analyses requires the credentialed data listed under Data availability, the trained model weights, and the fitted transforms and feature files derived from those data, none of which are in the release. Release of model weights requires a separate permission and privacy decision.

## AI usage

The authors used AI models as coding agents that drafted and ran analysis and figure code under the authors’ review, checked printed numbers against saved results, and drafted and edited text. These were Claude Opus 5.5, Claude Opus 5.6, Claude Fable 5.2, Claude Sonnet 5.5 and Claude Haiku 5.5 (Anthropic) in Claude Code, and GPT-5.6 Sol, GPT-5.6 Luna, GPT-5.6 Terra, GPT-6 Astra, GPT-6 Sol, GPT-6 Luna, GPT-6.1 Sol, GPT-6.2 Astra and GPT-6.3 Astra (OpenAI) in Codex. The authors reviewed and edited all AI output and take full responsibility for the content of this article.

## Acknowledgments

We thank the participants in every study analyzed here and the teams that created and shared the data. AI-READI was supported by the National Institutes of Health (award OT2OD032644). BRSET, MIMIC-III, MIMIC-IV, eICU, NWICU, HiRID and INSPIRE are hosted by PhysioNet.^44^ NHANES is conducted by the National Center for Health Statistics of the US Centers for Disease Control and Prevention, and KNHANES by the Korea Disease Control and Prevention Agency. E.W. and J.O.N. were supported by the National Institute of General Medical Sciences of the National Institutes of Health under award number T32GM144300. The content is solely the responsibility of the authors and does not necessarily represent the official views of the National Institutes of Health.

## Author contributions

E.W. conceived and designed the study, developed BRAN and performed the analyses. E.W. and J.O.N. wrote the manuscript. C.E. and E.P.X. provided machine-learning guidance, E.S. and J.O.N. suggested analyses, and J.-A.S. and J.C. provided clinical and ophthalmic guidance. J.-A.S., J.C. and E.P.X. supervised the work. C.E., E.S., J.-A.S., J.C. and E.P.X. critically revised the manuscript. All authors reviewed and approved the final manuscript.

## Extended Data

**Extended Data Figure 1.**
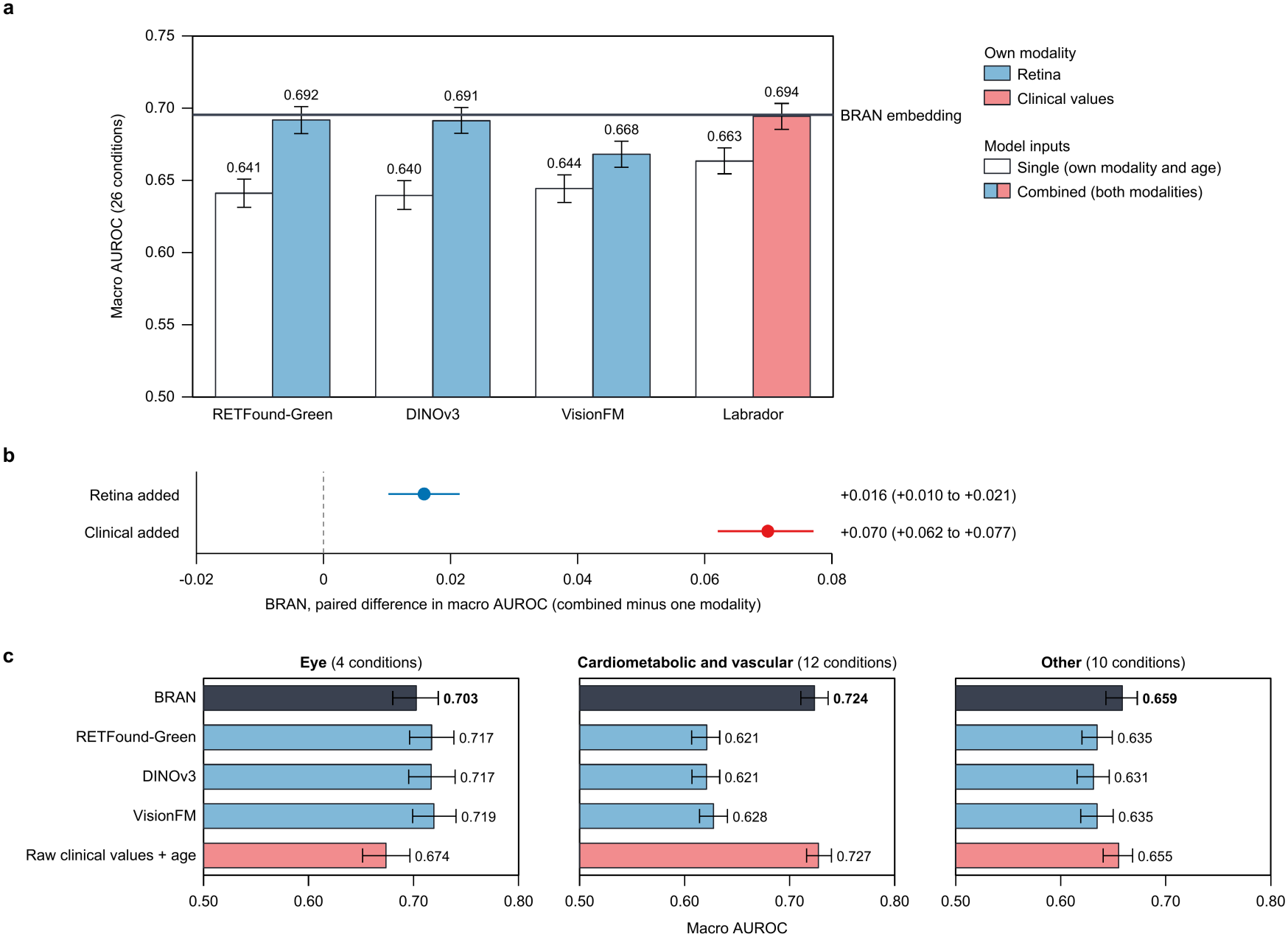
Foundation-model readouts and new combined models built on their features. **a**, Macro AUROC of a logistic readout on each foundation model’s features with age (open bars) and of a new combined model that adds the complementary modality to those features (filled bars, with BRAN’s clinical values and retinal input features added to Labrador). The line marks the BRAN embedding (0.695). A logistic readout of the clinical-only BRAN embedding (not drawn) scored 0.696, at the same level as the combined embedding (combined minus clinical-only -0.001, 95% CI -0.008 to 0.007). In all, 11 combined models were compared, four with all features, three reduced to 64 principal components and four with perceptron readouts. Combined models reduced to 64 principal components (not drawn) scored 0.696 to 0.697 and performed at the same level as BRAN, with paired intervals including zero. With multilayer perceptron readouts (not drawn), all four combined models fell below BRAN by 0.024 to 0.063, with all paired intervals excluding zero, while BRAN scored the same with a perceptron readout (difference 0.002, paired 95% CI -0.002 to 0.006). **b**, Gain in macro AUROC for BRAN’s native heads from adding the retina (blue) or clinical inputs (red). **c**, Macro AUROC by condition family, an analysis chosen after the results were seen. Error bars, 95% CIs.

**Extended Data Figure 2.**
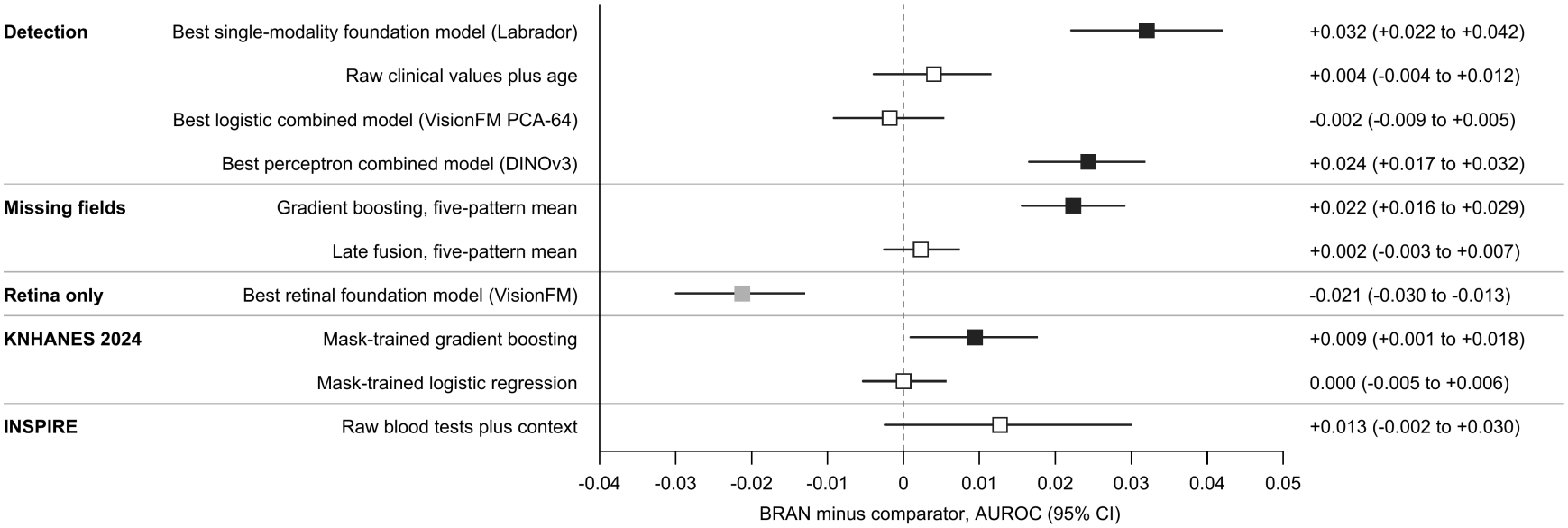
BRAN against prespecified and strongest comparators in each analysis. Paired differences in AUROC (BRAN minus comparator) with 95% CIs, family-adjusted for INSPIRE. The strongest combined comparators were chosen after the results were seen. With the retina and age, BRAN’s retinal-only embedding also trailed RETFound-Green (not drawn) by 0.018 (95% CI 0.011 to 0.026) and DINOv3 (not drawn) by 0.016 (0.009 to 0.024). Filled markers, interval above zero. Open markers, interval including zero. Gray markers, interval below zero. PCA-64, reduced to 64 principal components.

**Extended Data Figure 3.**
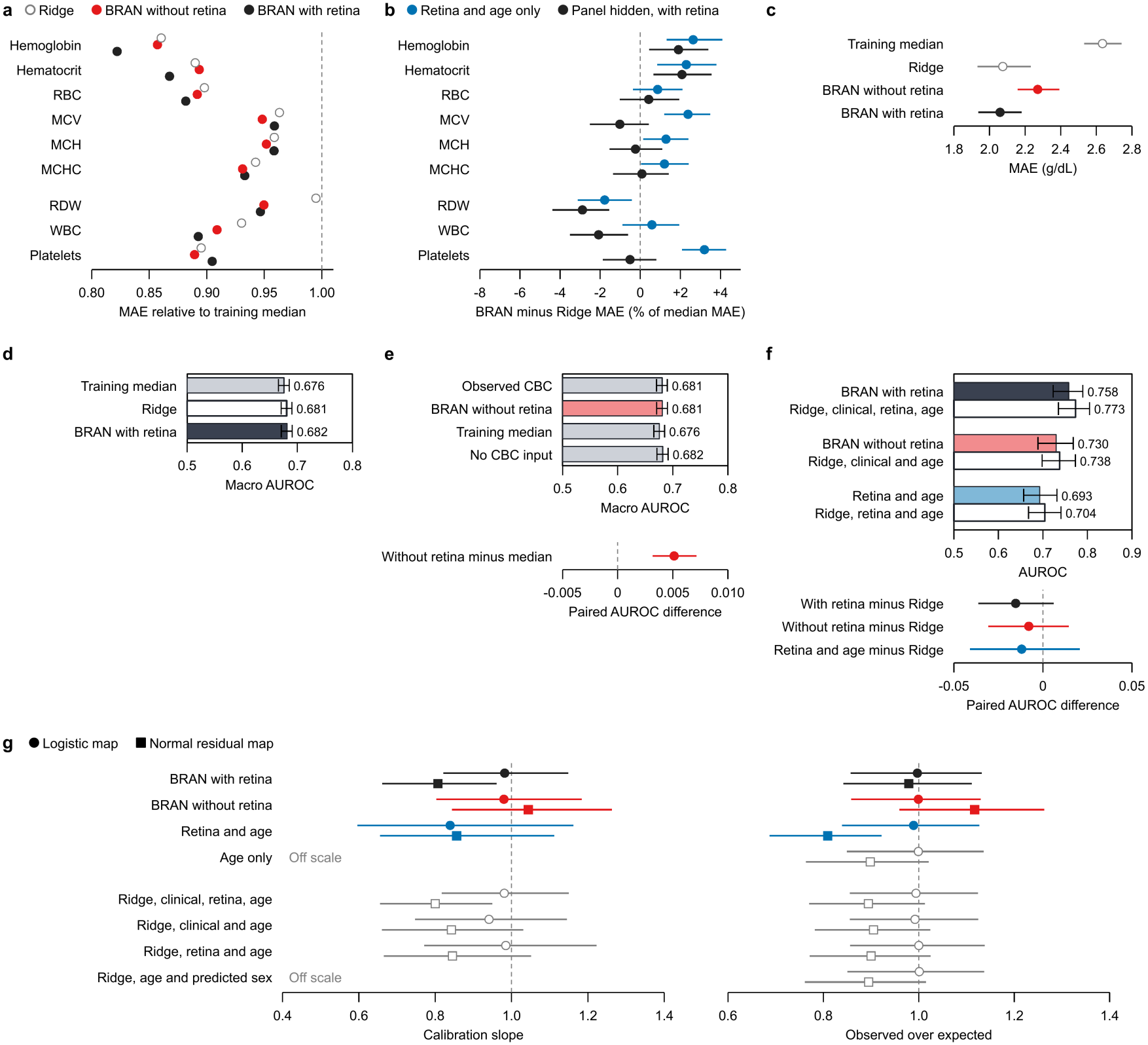
Linear and raw-feature comparators for blood count estimation. **a**, MAE relative to training-median imputation with the panel hidden. In a, c and d, ridge received the clinical values and age without retinal input. **b**, BRAN minus ridge given the same inputs plus 64 retinal components. **c**, Hemoglobin MAE below 12 g/dL. **d**, Macro AUROC over 25 conditions for one classifier given each arm’s estimated blood counts. **e**, Other arms of d, with a Bonferroni-adjusted difference. **f**, AUROC for hemoglobin below 12 g/dL. **g**, Calibration of the referral risk maps. Error bars, 95% CIs, in at least 1,880 development participants (c, at least 160 below 12 g/dL). Ridge reached similar or lower error than BRAN for seven of nine values, whereas BRAN had lower error for RDW and, given clinical inputs, white cell count. Below 12 g/dL, BRAN without the retina had higher error than ridge (by 0.196 g/dL, 95% CI 0.084 to 0.279). With clinical values, 64 retinal components and age, ridge correlations were 0.574 for hemoglobin and 0.547 for hematocrit (BRAN 0.553 and 0.517), with lower MAE in the four lowest hemoglobin bands. Ridge was more accurate than BRAN for six of nine values with the retina and age alone. With only the retina and age, BRAN did not consistently beat an age-only reference, with higher error for MCV (by 0.127 fL, 95% CI 0.064 to 0.188) and platelets (by 1.838 × 10³/µL, 1.164 to 2.545). No completed arm beat a classifier without blood counts (d,e). With the normal-residual map, BRAN with the retina gave overly extreme risks (g). A separately fitted quantile model raised interval coverage below 12 g/dL from 48.8% to 61.0% (48.9 to 71.4%). Ridge, age and predicted sex, ridge given age and the retina-predicted probability of female sex. Off scale, a calibration slope below the axis range. Abbreviations as in Figs. 1 and 4.

**Extended Data Figure 4.**
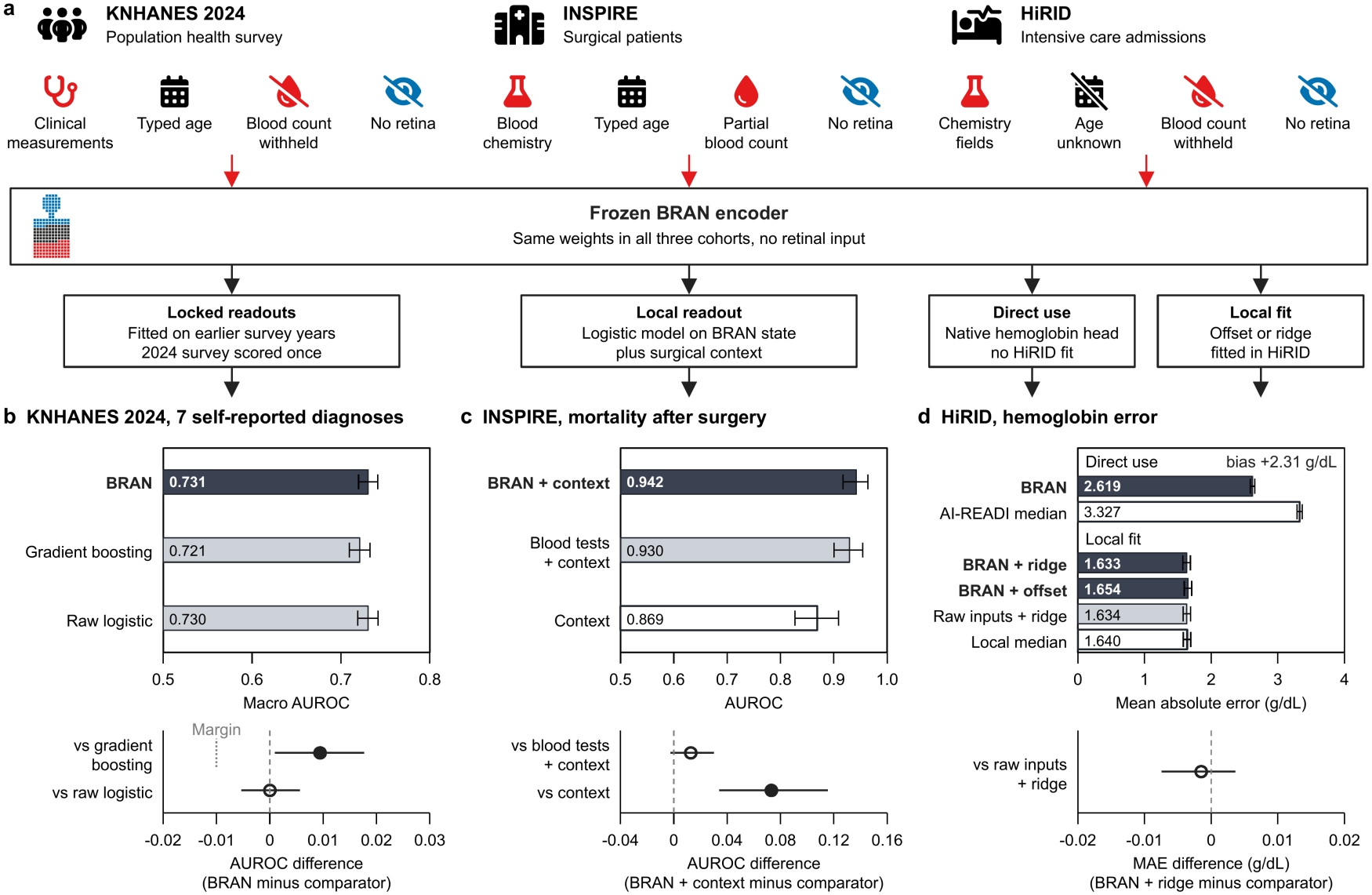
BRAN without retinal input in three external cohorts. **a**, Inputs and local fitting in each cohort. **b**, KNHANES, macro AUROC for seven self-reported diagnoses in 5,607 adults surveyed in 2024, with readouts fitted in 10,629 adults surveyed in 2022 and 2023. The dotted line marks the prespecified noninferiority margin (-0.010). The key secondary criteria were not met. With 250 fitting labels, BRAN performed at the same level as logistic regression (difference 0.0005, 95% CI -0.0032 to 0.0040, Holm-adjusted one-sided P = 0.400), and a ridge readout on the BRAN state estimated hemoglobin with 0.040 g/dL higher error than gradient boosting on raw inputs (95% CI 0.029 to 0.051), so noninferiority within 0.05 g/dL was not shown (Holm-adjusted one-sided P = 0.084). In the descriptive label-efficiency curve, with 500 fitting labels, BRAN trailed logistic regression (-0.004, 95% CI -0.007 to -0.001), and in men the primary difference was 0.007 (95% CI -0.007 to 0.020), an interval that included zero but whose lower bound lay above the noninferiority margin. Bias of the native hemoglobin head differed by sex (-0.885 g/dL in men, 95% CI -0.934 to -0.837, and 0.707 g/dL in women, 0.662 to 0.752). **c**, INSPIRE postoperative mortality AUROC. **d**, HiRID hemoglobin MAE (g/dL), from direct use on all scored ICU admissions or from a separate study with local fitting, which are not paired. Upper plots show estimates and lower plots paired differences (BRAN minus comparator). Open bars, constant or context-only baselines. Filled markers, interval excluding zero. Open markers, interval including zero. Error bars, 95% CIs, with the INSPIRE paired differences adjusted for two comparisons. ICU, intensive care unit. MAE, mean absolute error. Icons from Font Awesome Free (CC BY 4.0).

**Extended Data Figure 5.**
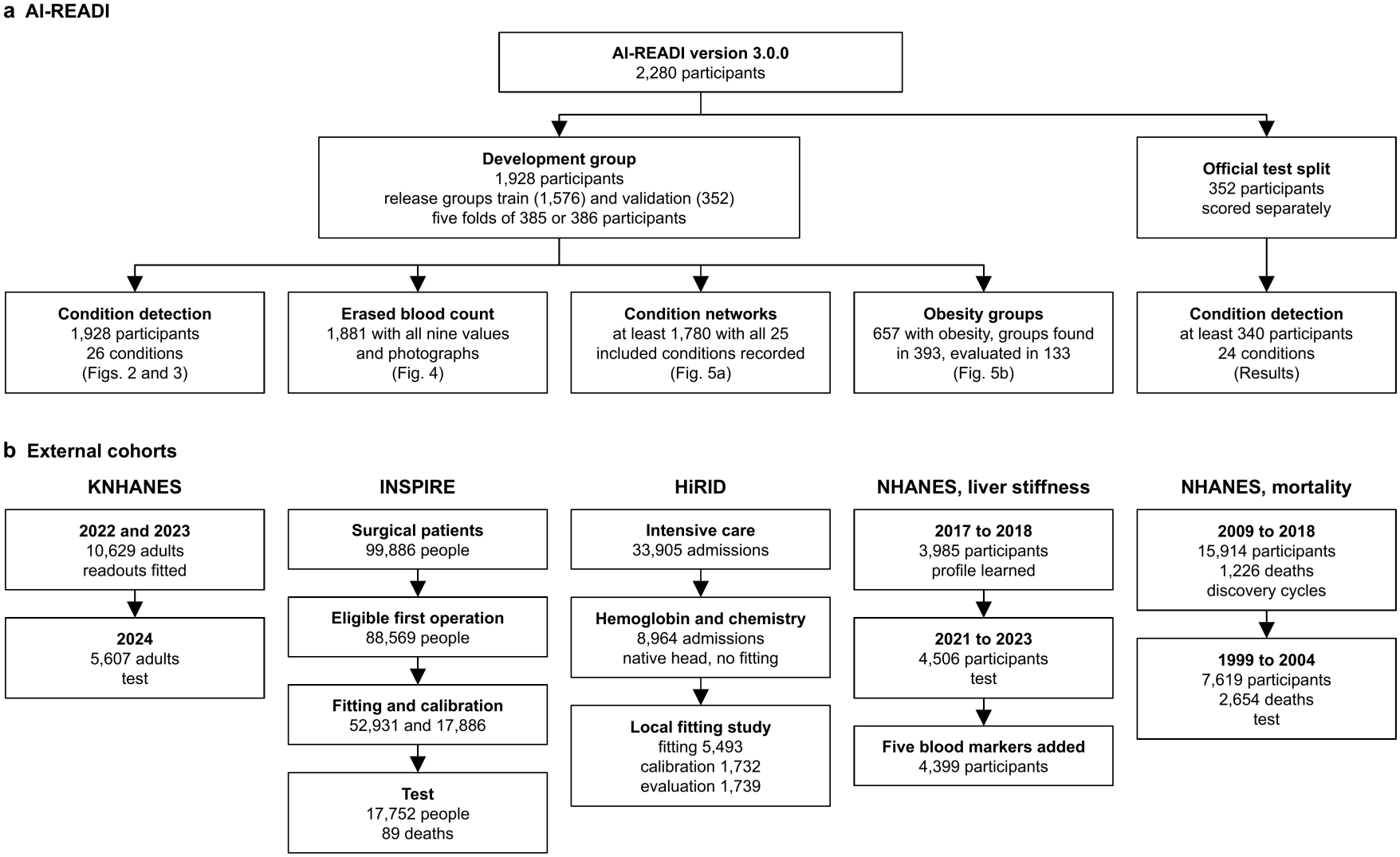
Participants in each analysis. **a**, AI-READI participants, from the release to each analysis. Condition networks needed 25 of the 26 conditions recorded, all but prediabetes. Obesity groups were defined in 393 participants, characterized in 131 and evaluated in 133. **b**, External cohorts. INSPIRE counts each person once, at their first operation, and HiRID counts ICU admissions. ICU, intensive care unit.

