## Supplemental File for "BRAN learns a unified patient representation from incomplete blood, retinal, and clinical data"

#### Supplementary Methods

These Supplementary Methods give the technical detail behind the Methods in the main text, under the same seven headings. Supplementary Tables 1 and 2 describe the clinical inputs and the conditions, Supplementary Table 3 summarizes the external studies, Supplementary Table 4 lists the training and analysis settings and Supplementary Tables 5 to 8 give further results. Citation numbers refer to the reference list of the main text.

##### Study populations and data sources

###### *Study design and analysis populations*

AI-READI supplied the paired development population for five participant-disjoint outer folds.[17,18] The native condition evaluation included 1,928 participants. All fold-specific preprocessing used training participants only. The official AI-READI test split had been accessed during model development and is reported separately from the development folds. Retinal photographs from BRSET and clinical records from MIMIC-III, MIMIC-IV, eICU, NWICU and NHANES entered training as single-modality sources, and each source contributed only the observations permitted for it.[19–24] The NHANES training source was built from the 2005 to 2006 and 2007 to 2008 cycles only. Counts of people, encounters, images and training exposures are specific to each source. We did not assume that people were distinct across sources or sum these counts into a single population.

BRAN was trained in three stages in each outer fold, and each stage continued from the model of the same fold. The first stage used AI-READI alone. It ran 1,500 updates on the reconstruction objective and then 1,500 updates that added the condition and blood-count heads. The second stage added the single-modality sources and ran 3,000 updates. The final stage added the input map of Equation S1 and ran another 3,000 updates with the losses given below and a distillation term toward the second-stage model. Every result in this paper comes from the final stage, and the second-stage model is not used at inference. State scales were computed from each fold’s training participants only.

Analyses that need one shared embedding use the encoder of a single fold. The condition networks, KNHANES, INSPIRE, both HiRID studies and the mortality distance use fold 0. The obesity analysis uses fold 4 because its groups were evaluated in the fold-4 participants, whom that encoder had not trained on, and the liver analysis kept the fold-4 encoder of the exploratory NHANES analyses that preceded it. In the exploratory survey series, profiles learned from clinical-only states used fold 4 and retina-taught profiles used fold 0 (Supplementary Table 5). States from different folds are never pooled. Splitting participants within one fold’s embedding does not undo the encoder’s earlier training on them.

We analyzed AI-READI version 3.0.0, MIMIC-III version 1.4 and INSPIRE version 1.4.2, which the main text lists with the other releases under Data availability. The training counts in Fig. 1a describe the final training stage.

#### BRAN architecture and training

##### *Clinical inputs, retinal inputs and missing observations*

BRAN takes 43 continuous clinical inputs, of which 33 are blood tests and ten are body measurements and vital signs (Supplementary Table 1). The input layer also holds five more continuous slots and 11 yes-or-no history slots, which were switched off in every analysis. Retinal images enter as 384-dimensional features from an adapted DINOv3-S/16 encoder. Age is represented by seven typed features that distinguish reported, coarsened, right-censored and unknown age.

Every multilayer perceptron (MLP) in BRAN has one hidden layer of 128 units with a SiLU activation. The model has 478,160 trainable parameters, of which the condition head holds 5,018 and the blood-count head 1,737. The retinal encoder is frozen and is not part of this count.

Let $z_j$ be a recipient-fold normalized clinical value, $v_j$ its valid visible-input mask and a the typed age vector. A value is valid only if it is observed, eligible for the calling analysis, among the fixed 43 fields and finite. Only valid values are copied into an otherwise zero tensor, so hidden

NaNs are never multiplied by zero. BRAN applies a scaled inverse hyperbolic sine map to this tensor before both the clinical MLP and the linear residual input.

$$u_j = 3\,\mathrm{asinh}\left(\frac{z_{\mathrm{clean},j}}{3}\right) \tag{S1}$$

$$h_c = I_c\left(f_c([u, v, a]) + W_c u\right) \tag{S2}$$

Here $I_c$ indicates at least one valid clinical field. The map does not transform masks, age, reconstruction targets or reported assay units. For a completion target, the value and its availability flag are erased before encoding, and whole-CBC erasure removes all nine values and flags together. Retinal pooling uses a learned gate-weighted feature mean, an equally weighted valid-image dispersion about that mean and a linear residual of the raw feature mean. The number of valid images determines retinal availability. If neither clinical physiology nor retina is available, the model abstains even when age is known.

##### *Hierarchical state and native heads*

The state has shared, retinal-associated and clinical-associated blocks of 64 dimensions each. The approximate posterior is hierarchical, so both private blocks condition on the same shared sample rather than forming independent blocks of a diagonal joint Gaussian.

$$q(s, z_r, z_c) = q(s)q(z_r|s)q(z_c|s) \tag{S3}$$

$$q(s) = N\left(\mu_s, \mathrm{diag}\left(e^{\ell_s}\right)\right) \tag{S4}$$

$$q(z_r|s) = N\left(A_r s + I_r \Delta\mu_r, \mathrm{diag}\left(e^{\ell_{r|s}}\right)\right) \tag{S5}$$

The clinical-private posterior has the analogous form. The shared log variance is clipped to -8 through 4. An available private block adds encoder mean and log-variance increments to a learned conditional prior given the shared state, and the resulting log variance is clipped to the same bounds. When a modality is absent, its increment is removed but its conditional prior remains, so the private block is not simply zero. The stored private marginal variance includes propagated shared uncertainty.

$$\mu = \left[ \mu_s, A_r \mu_s + I_r \Delta \mu_r, A_c \mu_s + I_c \Delta \mu_c \right] \in \mathbb{R}^{192} \tag{S6}$$

$$\hat{p} = \sigma \left( W_D \mu + b_D \right), \hat{y}_{\text{CBC,norm}} = W_C \mu + b_C \tag{S7}$$

Native inference uses the posterior mean $\mu$. The sigmoid head yields 26 probabilities. The linear CBC head yields nine estimates on the uncompressed recipient-fold target scale, which are returned to original units with the fold training median and IQR. This nine-output head is distinct from the auxiliary 48-output clinical decoder and the visible-value anchor. A posterior state variance is not by itself a calibrated clinical assay interval.

##### *Native supervised losses and final training stage*

The disease loss averages masked, endpoint-specific positive-weighted binary cross entropy within each condition and then averages the 26 endpoint means. Empty endpoints contribute zero through a denominator clamped at one. The CBC loss uses originally observed targets that were explicitly hidden from the encoder. Let $m^*_{ij}$ indicate a finite hidden target, $n_i$ the number of such targets in participant i and $s_i$ indicate that participant i has at least one such target and non-abstaining physiology.

$$L_{\text{CBC}} = \frac{1}{\max\left(1, \sum_i s_i\right)} \sum_{i=1}^{N} s_i \frac{\sum_j m^*_{ij} \rho\left(\hat{y}_{ij} - y_{ij}\right)}{\max\left(1, n_i\right)} \tag{S8}$$

The smooth-L1 function is $\rho(e) = e^2/2$ for $|e| < 1$ and $|e| - 1/2$ otherwise, with errors on the normalized target scale. Targets are averaged within each participant, and participants are then weighted equally. The paired native supervised component is $L_D + 0.5\ L_{\text{CBC}}$, which is one part of the full training objective.

The final stage ran 3,000 updates in each of the five folds with paired batch size 96, source batch size 128, AdamW learning rate $5 \times 10^{-5}$, weight decay $10^{-4}$ and gradient clipping at 5. Fold f used seed 95101 + f, and the batch sampling, masks and age draws of each update came from generators keyed by that seed, the update number and a fixed salt. A 100-update pilot in fold 0 checked the run, and its models were discarded. The state-preservation coefficient is 0.1. The source-CBC term ramps to 0.1 over 300 updates and is multiplied by the 0.5 completion coefficient. Unpaired sources provide observed reconstruction targets but no synthetic paired observations or disease labels.

Inputs were hidden on fixed cycles over updates. In paired and unpaired batches alike, each observed clinical field was hidden independently, with a probability that cycled through 25%, 50% and 75% from one update to the next. Paired updates cycled through five input routes, both modalities in three consecutive updates, then the clinical input only and then the retinal input only. The CBC completion term cycled through six patterns, in which one CBC value, the whole CBC or the red-cell values were hidden, each with and without the retina, and the single hidden value rotated through the nine CBC values. In every batch, each reported age was made unknown with probability 10%, coarsened to a five-year interval with probability 10% and kept with probability 80%, independently for each person.

##### *Full update objective*

The paired objective of each update in the final stage is

$$L_{\text{paired}} = L_{\text{gen}} + L_D + 0.5\, L_{\text{CBC}} + 0.1\, L_{\text{state}} + L_{\text{pred}} \tag{S9}$$

$L_{\text{gen}}$ sums the hidden clinical and retinal Gaussian negative log likelihoods, 0.1 times their visible counterparts, the conditional KL divergence weighted by $0.001 \min(1, (t + 1)/300)$ and 0.1 times the visible-value anchor error. The clinical likelihood uses a diagonal plus rank-3 covariance. $L_{\text{state}}$ is the mean squared difference between the state means of the model and the frozen second-stage model, scaled by that model’s training SD floored at one. $L_{\text{pred}}$ matches the second-stage model’s condition logits and CBC outputs under the route masks and under availability masks borrowed from unpaired batches. Unpaired batches add reconstruction and CBC terms with weight $w_t = 0.1 \min(1, (t + 1)/300)$, and the update gradient is

$$g = \nabla L_{\text{paired}} + \alpha\, \nabla \left( w_t L_{\text{gen}}^{\text{source}} \right) + \nabla \left( 0.5\, w_t L_{\text{CBC}}^{\text{source}} \right) \tag{S10}$$

$$\alpha = \min \left( 1, \frac{\left\| \nabla \left( L_D + 0.5\, L_{\text{CBC}} \right) \right\|}{\left\| \nabla \left( w_t L_{\text{gen}}^{\text{source}} \right) \right\|} \right)$$

The unpaired generative gradient therefore never exceeds the supervised gradient in norm. $g$ is clipped to norm 5 before the AdamW step, all parameters except the frozen retinal encoder and the second-stage model are updated, and the weights after 3,000 updates are kept without early stopping. These expressions follow research/bran_multisource_continuation_v6.py and research/bran_multisource_training_v2.py in the code release.

Training used no graphics processor. On an Apple M3 Pro laptop processor with 36 GB of memory, the final stage took about 2.5 minutes per fold and the second stage about 3 minutes per fold.

##### *Adaptation of the retinal encoder*

The retinal encoder was adapted by self-supervised masked latent prediction for eight epochs on 115,273 images, none of them from AI-READI. These were 16,266 images from BRSET, 4,512 from ODIR,[31] 1,994 from JSIEC[32] and 92,501 from a public Kaggle collection that merges the EyePACS,[33] APTOS and Messidor[34] diabetic retinopathy datasets. Each photograph was encoded at 224 pixels as the mean of its final-layer patch tokens.

#### Disease detection and foundation-model comparisons

##### *Condition discrimination and matched readouts*

For endpoint j and outer fold f, AUROC compares every positive score with every negative score, and ties contribute one half. Fold-level AUROCs are combined with weights equal to the number of participants evaluable for that endpoint in that fold ($n_{jf}$ in S12), and macro AUROC then gives each of the 26 endpoints equal weight.

$$\mathrm{AUC}_{jf} = \frac{\sum_{i \in P} \sum_{k \in N} \left[ 1\left(\hat{p}_i > \hat{p}_k\right) + \frac{1}{2} 1\left(\hat{p}_i = \hat{p}_k\right) \right]}{\left|P_{jf}\right| \left|N_{jf}\right|} \tag{S11}$$

$$\mathrm{AUC}_j = \frac{\sum_f n_{jf} \, \mathrm{AUC}_{jf}}{\sum_f n_{jf}}, \mathrm{AUC}_{\mathrm{macro}} = \frac{1}{26} \sum_{j=1}^{26} \mathrm{AUC}_j \tag{S12}$$

Endpoint-fold subsets without both classes are omitted. A released endpoint requires at least 20 cases and 20 noncases across retained folds, and the 26-endpoint macro requires all endpoints. Native heads are not refitted at evaluation. The condition atlas uses 1,000 shared participant-within-fold bootstrap draws with seed 98571 and at least 900 valid draws. The foundation-model comparisons, including the condition-family summaries, share one separate matrix of 1,000 draws with seed 91501 and at least 900 valid draws, so intervals from the two analyses are not interchangeable even when point estimates agree. The condition-family contrasts compare the combined native heads with the clinical-only and retinal-only native routes, with the tuned readout of the BRAN clinical-route state and with tuned raw clinical values and age, each within the three condition families, and these 12 one-sided tests form one Holm family at $\alpha = 0.05$.

Readouts on frozen representations are fitted separately. For logistic readouts with features x standardized within the fitting role, the unweighted L2 objective can be written in sum-loss form with an unpenalized intercept.

$$\hat{p}_i = \sigma\left(b + \tilde{x}_i^T \beta\right), L_{\text{logit}} = \sum_i \text{BCE}\left(y_i, \hat{p}_i\right) + \frac{\|\beta\|^2}{2C} \tag{S13}$$

The fixed protocol uses $C = 1$. The tuned AI-READI logistic protocol selects among 13 C values from $10^{-4}$ through $10^2$, evenly spaced on the log scale, by mean validation log loss in five inner folds, with ties favoring smaller C. Scaling is fitted inside the relevant training fold. The tuned outer fit uses lbfgs with 5,000 maximum iterations and the recorded lower-C nonconvergence fallback. The BRAN state entered these readouts without a separate age term, because its encoder already receives typed age, whereas each foundation-model representation and the raw clinical values entered with age. Each combined model adds the raw clinical values and their observation flags to a retinal foundation-model representation with age, and the combined Labrador model adds the raw clinical values and flags, BRAN’s retinal features and their flag, and age to the Labrador representation. Labrador received the laboratory values that were observed and eligible, each mapped through a fixed analyte map to its Labrador token and to its position in the MIMIC empirical distribution of that laboratory item, with at most 64 tokens per person, and its representation has 1,024 dimensions. Combined models reduced to 64 principal components fit the components on the training rows of each split.

Perceptron readouts had one hidden layer of 16 or 64 units and an L2 penalty of $\alpha/(2N)$ times the squared norms of both weight matrices, with $\alpha$ of 1,000, 100, 10 or 1 and N the number of training rows for the endpoint. They were trained with Adam at learning rate $10^{-3}$ in batches of 128 for at most 100 epochs, with early stopping after 10 epochs without improvement in inner validation log loss. Width and penalty were chosen by the mean inner-fold log loss, with ties going to the narrower and more penalized setting, the outer refit ran for the median of the inner best epochs, and initial weights came from seeds keyed by 20261001 together with the arm, fold, width and endpoint. The comparisons also used one-sided Bonferroni lower bounds at $\alpha = 0.05$ within four comparator families. These compared the native heads with the five tuned logistic comparators (raw clinical values with age and the four combined models), which formed the primary family of a protocol written after the earlier prespecified benchmark, the native heads and the perceptron readout of the BRAN state each with the four combined perceptron readouts, and BRAN’s retinal-only state with the three retinal foundation models given age. The perceptron and retina-only families were added after that benchmark.

Native heads and independently fitted readouts are distinct estimators. BRAN’s encoder and native heads were trained with the AI-READI condition labels, which the foundation models did not receive. Raw clinical values plus age, which pass through no pretrained encoder and no upstream label training, scored within 0.004 of the BRAN state (paired 95% CI -0.0039 to 0.0116), so a lead of similar size over the single-modality foundation models does not require upstream label exposure. A BRAN state trained without the condition labels was not evaluated. Six of the 26 conditions (elevated A1C, high blood pressure, high cholesterol, obesity, prediabetes and type 2 diabetes) may be defined from measurements BRAN receives as inputs, and without them the combined-model comparison reached the same conclusions. Extended Data Figs. 1 and 2 report the raw clinical and PCA-64 controls.

Because the retinal-only route receives typed age, we ran a post hoc age check in participants with recorded age for hearing impairment, osteoporosis and type 2 diabetes, the three conditions reported as detected from the retina alone. One logistic readout received age and age squared, and a second also received the logit of BRAN’s held-out retinal-only native probability. Both were fitted and scored inside each outer fold, using only the participants of that fold, whom its encoder had not seen. Within the fold we used five-fold cross-validation stratified by the condition, scaled age in the fitting part and averaged the decision values over 20 repeats of the split (seeds 20261221 to 20261240). AUROC was pooled over the five outer folds, and paired 95% intervals use 1,000 participant-within-fold bootstrap draws with seed 20261106. AUROC rose from 0.759 to 0.771 for hearing impairment, from 0.710 to 0.717 for osteoporosis and from

0.539 to 0.674 for type 2 diabetes. The mean of the five within-fold differences was 0.0154 (0.0027 to 0.0281), 0.0096 (-0.0027 to 0.0214) and 0.1546 (0.1243 to 0.1862). A further check added clinical site indicators to both readouts, with sites of fewer than 20 participants pooled.

A first version scaled age over all eligible participants, fitted each readout on four outer folds and scored the fifth. Its fitting scores came from encoders that had trained on the scored participants. The gains were 0.0153 (0.0044 to 0.0262) for hearing impairment, 0.0118 (0.0015 to 0.0220) for osteoporosis and 0.1419 (0.1119 to 0.1725) for type 2 diabetes, and with site 0.0150 (0.0044 to 0.0257), 0.0100 (0.0001 to 0.0198) and 0.0611 (0.0410 to 0.0830). Scaling age within the fitting folds alone left these gains unchanged to three decimals. Each version followed a protocol written before its results were seen. Sex could not be added because the AI-READI release used here leaves the sex and race fields blank for every participant.

##### *Condition families and foundation-model features*

The families were eye conditions (glaucoma, age-related macular degeneration, cataracts and dry eye), cardiometabolic and vascular conditions (circulation problems, elevated A1C, heart attack, high and low blood pressure, high cholesterol, kidney problems, obesity, other heart issues, prediabetes, stroke and type 2 diabetes) and the remaining ten conditions.

Retinal features were averaged over each participant’s photographs. RETFound-Green[25] (v0.1 weights, 392 pixels) and DINOv3 (ViT-S/16 LVD-1689M weights, 256 pixels) gave the mean of their final-layer patch tokens (384 features each), and VisionFM[9] (fundus weights, 224 pixels) gave the class tokens of its last four layers (3,072 features). Labrador received up to 31 laboratory values mapped to its vocabulary and gave the mean of its final hidden states (1,024 features).

#### Blood-count completion and missing-data experiments

##### *CBC error, linear controls and uncertainty*

We report hemoglobin, hematocrit, red cells, MCV, MCH, MCHC, RDW, white cells and platelets in their clinical units. Single-target hiding, red-cell-family hiding, whole-CBC hiding with and without retina and retina-plus-age input are separate settings. The principal MAE analysis selects people with originally complete CBC and available retina. It evaluates artificial hiding of observed assays, not accuracy for naturally missing targets whose true values are unknown.

$$\mathrm{MAE}_j = \frac{1}{n_j} \sum_{i \in E_j} \left| \hat{y}_{ij} - y_{ij} \right| \tag{S14}$$

Ridge controls minimize squared training error plus $\alpha\|\beta\|^2$ with an unpenalized intercept, and their scaling and penalty selection occur within fitting roles. The completion protocol considers 13 $\alpha$ values from $10^{-2}$ through $10^4$, evenly spaced on the log scale, selects by pooled MSE over five inner folds drawn with seed 20261001 for each outer fold and value, and resolves ties toward larger $\alpha$. Age-only reference fitting is external to the BRAN route, which otherwise abstains without physiology. The ridge comparators with predicted sex used the probability of female sex from a standardized L2 logistic classifier fitted on person-level mean retinal features in BRSET, which records sex. Its C was chosen from 0.001, 0.01, 0.1 and 1 by five-fold person-level cross-validated AUROC with ties to the smaller C (lbfgs, at most 5,000 iterations, seed 20261002), and the classifier was applied unchanged to AI-READI retinal features.

$$L_{\mathrm{ridge}} = \sum_i \left( y_i - b - \tilde{x}_i^T \beta \right)^2 + \alpha \|\beta\|^2 \tag{S15}$$

The completion bootstrap uses 1,000 matched participant-within-fold draws with seed 99221 and requires at least 900 finite draws for an interval. Contrasts use identical eligible outcomes and shared draws. We report signed bias, low-value coverage and interval score in addition to MAE, and correlation is not used in place of error or calibration. The low-hemoglobin research cutoff of 12 g/dL is not a sex-specific clinical diagnosis. Interval coverage for hemoglobin below 12 g/dL comes from a separate analysis that kept the encoder and the native CBC head frozen and fitted the quantile model on the frozen state. In that analysis the native interval of each CBC value is a split-conformal 90% interval. Within each held-out outer fold, participants are ordered by the SHA-256 hash of a fixed salt and their identifier, without reference to any outcome, and the first half of the fold, rounded down, forms the calibration half and the rest the scoring half. For each value and input setting with at least 20 observed values in the calibration half of a fold, the radius is the k-th smallest of the n absolute errors in that half, with k equal to $0.9(n + 1)$ rounded up, and the interval is the estimate plus or minus that radius. Intervals are formed, and coverage, width and interval score are computed, only in the scoring halves, so no calibration participant contributes to them. The separately fitted quantile model is conformalized in the same halves, with both of its bounds widened by the same rank of the larger of the two bound violations, floored at zero so that its intervals are never narrowed. These summaries use their own bootstrap of scoring-half participants within folds, with 1,000 draws, seed 98351 and at least 900 valid draws. On the official test split, the hemoglobin MAE contrast used the five-fold ensemble, with the fold-0 deployed model as a sensitivity analysis, whereas the referral net-benefit contrast at a risk threshold of 0.1 used the fold-0 deployed model, whose single-model predictions match the source of the risk recalibration, and its five-fold-mean version was descriptive without a criterion. Fig. 4b lists illustrative adult reference intervals beside the errors, with separate intervals for women and men for hemoglobin, hematocrit and red cell count and one interval for each of the other six values. These intervals do not establish clinical diagnoses. Sex was not inferred for assigning reference intervals.

##### *Incomplete-observation evaluation*

Controlled removal of 25%, 50% and 75% of clinical fields, retinal removal and clinical-physiology removal are distinct from natural availability, and compared arms receive common mask streams. Evaluation masks removed each observed clinical field at random, with one random matrix (seed 93711) shared by the three removal rates, so the masks are nested. Abstention is not a negative diagnosis or a successful normal reconstruction. Fig. 3a,b compares the native heads with four comparators, each fitted on every outer-training fold and scored on the same held-out rows and masks.

The comparators were trained on augmented copies that follow BRAN’s training masks. Each outer-training participant contributed five copies, one for each position of BRAN’s route cycle. The three copies with both modalities received the hiding rates of 25%, 50% and 75% once each in a random rotation, the clinical-only copy received one of these rates at random, and each copy received BRAN’s reported-age coarsening. Copies without visible physiology were dropped, and each copy kept its participant’s inner fold. Mask draws in fold f used seed 97301 + f, and the age draws were keyed by that seed, the copy position and 97331. The test removal rates therefore equal the training rates and both are random, so the test measures robustness to random removal rather than to natural missingness.

Histogram gradient boosting[35] handled missing values natively and received clinical values, observation flags, typed age, 64 retinal principal components and a retina flag. It used fixed settings without tuning (200 iterations, learning rate 0.05, at most 15 leaves, at least 20 samples per leaf, L2 penalty 1, 255 bins, no early stopping and no class weights) and random state 97501 + f in fold f. Multiple imputation by chained equations[36] used the IterativeImputer of scikit-learn with Bayesian ridge models and posterior sampling, and gave five imputations (10 rounds, tolerance $10^{-3}$ and median initialization), fitted on the unmasked outer-training rows with any physiology, with random state 97401 + 10 f + imputation index in fold f. Each imputation was followed by a logistic readout with mask indicators whose C was selected on the first imputation and reused for the others, and probabilities were averaged over imputations. Median imputation used training-fold medians with mask indicators and a tuned logistic readout. Late fusion averaged tuned clinical and retinal logistic readouts over the modalities present. Logistic C was chosen from 0.01, 0.1, 1 and 10 by mean inner-fold AUROC with ties to the smaller C, and fits used standardized features, lbfgs and at most 5,000 iterations. Retinal principal components were fitted on outer-training participants with a retinal input.

The primary contrast was BRAN minus gradient boosting in macro AUROC averaged over five patterns (25%, 50% and 75% field removal, retina removed and all clinical measurements removed). The other contrasts are descriptive. Paired intervals use 1,000 participant-within-fold draws with seed 98551, shared by every arm, and at least 900 valid draws. Fewer than 20 participants abstained under any pattern. At least 1,920 participants were scored under every pattern.

##### *Hemoglobin bands and downstream use of completed values*

For hemoglobin we also compared the mean estimate with the mean measured value in seven bands of the measured value (below 11 g/dL, 1 g/dL bands from 11 to 16 g/dL, and 16 g/dL and above), with 95% intervals for the mean difference from the same participant bootstrap.

To test whether completed values were usable downstream (Extended Data Fig. 3d,e), an L2-penalized logistic classifier for each of 25 conditions (elevated A1C, which is defined by an assay, was excluded) was trained on measured CBC values in the outer training folds and applied unchanged to held-out participants whose CBC was replaced by BRAN, ridge or median estimates, with a classifier given no CBC input as the reference.

### Clinical characterization

#### *Conditional disease profiles and graph communities*

For each of the three input settings, we fitted condition profiles in the same AI-READI development participants with the fold-0 encoder, which had trained on most of them. AI-READI records prediabetes only for people without type 2 diabetes, so requiring both labels would leave out everyone with type 2 diabetes. We therefore left prediabetes out, and at least 1,780 participants with the other 25 conditions recorded entered. Inputs are all 43 clinical fields with age, the retina with age, or both. The design jointly contains the 25 condition indicators, standardized age and age squared, site and the original clinical observation fraction. States in every setting use the centers and population SDs of the combined setting. A rank-aware singular value decomposition estimates the identifiable condition coefficients. Because every profile is adjusted for the other conditions, similarity describes shared state signatures and not co-occurrence.

$$B_r = R^{-1}\left(X R^{-1}\right)^{+}\left(Z_r - \mathrm{mean}(Z_r)\right) \tag{S16}$$

$$u_{rj} = \frac{B_{rj}}{\left\|B_{rj}\right\|_2}, C_{r,jk} = u_{rj}^T u_{rk}, \Delta_{jk} = C_{\mathrm{both},jk} - C_{\mathrm{clinical},jk} \tag{S17}$$

R is the diagonal matrix of design-column root mean squares, with zero RMS replaced by one. The scaled pseudoinverse and the centered state convention preserve the rank rule. Profiles with nonidentifiable coefficients or zero norm are unsupported.

A supported profile requires at least 100 people, 20 cases and 20 noncases, and all 25 conditions met this rule. Displayed edges are the union of each profile’s three positive-cosine neighbors. Unweighted greedy modularity at resolution 1 runs independently in each setting, and the NetworkX spring layout is descriptive only. Community symbols, node positions and community labels are specific to a setting and do not represent patient subtypes, mechanistic syndromes, stability or significance.

The paired family holds all 300 pairs of the 25 conditions. One thousand common participant resamples (seed 20261021) refit the profiles with the encoder, scales and nuisance design fixed.

For each pair j, $s_j$ is its marginal bootstrap SD. The band is calibrated on the maximum absolute centered error divided by these fixed SDs, over bootstrap rows that are complete for every pair.

$$M_b = \max_j \frac{\left|\Delta_j^{(b)} - \hat{\Delta}_j\right|}{s_j}, c_{0.95} = Q_{0.95}^{\text{higher}}(M_b) \tag{S18}$$

$$I_j = \left[\hat{\Delta}_j - c_{0.95} s_j, \hat{\Delta}_j + c_{0.95} s_j\right] \tag{S19}$$

$$p_{j,\text{tail}} = \frac{1 + \sum_{b \in B} 1\left\{M_b \geq \left|\hat{\Delta}_j / s_j\right|\right\}}{|B| + 1} \tag{S20}$$

The procedure requires at least 900 complete rows, and all 1,000 were complete. A direction is assigned only when the interval strictly excludes zero and the adjusted tail is at most 0.05. One of the 300 pairs met this rule, osteoporosis with cataracts. This is neither a fully studentized bootstrap nor an exact randomization procedure, and it does not guarantee finite-sample familywise coverage. Its uncertainty does not include encoder learning or the selection of questions after results were seen.

An earlier version of this analysis kept prediabetes and therefore held no one with type 2 diabetes. Supplementary Table 6 gives both versions for the two pairs whose interval excluded zero in either one.

##### *Obesity grouping and fixed combined-label recovery*

The analysis uses combined fold-4 states from 33 blood fields, retina and age. BMI and vital signs are excluded, but glucose and HbA1c remain. The frozen pipeline uses eight-dimensional UMAP (30 neighbors, minimum distance 0.1, 200 epochs, random state 93501) and K-means with K = 3 (20 initializations, at most 300 iterations, random state 93501). Discovery uses participant folds 0 to 2, characterization uses fold 3 and evaluation uses fold 4, all with the same encoder. The stability criterion for the full pipeline requires at least 18 of 20 resampled refits to succeed and, in both the characterization and the evaluation folds, a median adjusted Rand index of at least 0.75 and a 2.5th percentile of at least 0.50. The Methods report the values reached. The evaluation-fold glucose comparisons for the blood, retinal and combined groupings and for the combined grouping minus each of the other two form a five-member Holm family, with 1,000 resamples (seed 106122), at least 900 valid draws and 99% Bonferroni intervals.

Label recovery predicts membership in group C, the combined group with the highest mean continuous glucose monitoring value in the characterization fold, against the other two groups. It keeps that target fixed and never supplies the combined state that defined it as a predictor. Three base models use all 43 raw clinical values plus age and flags, glycemic context G, or a clinical-only state plus G, where G contains age, BMI, glucose, HbA1c, discovery-standardized squared terms and flags. Each augmented arm adds a separate retinal-only state. All arms share eligibility and use preprocessing fitted in discovery folds only.

$$\mathrm{LL}_{\mathrm{bits}} = -\frac{1}{n \log 2} \sum_{i} \left[ y_i \log \hat{p}_i + (1 - y_i) \log \left( 1 - \hat{p}_i \right) \right] \tag{S21}$$

Six L2 logistic readouts use C = 1, lbfgs, 2,000 iterations, tolerance $10^{-8}$, no class weighting and seed 106222. Fold 3 fixes a membership threshold at a prevalence quantile. Evaluation log loss is in bits per person. The three paired increments from adding the retinal state use 1,000 shared evaluation-person resamples with seed 106222, at least 900 jointly valid draws, linear percentile interpolation and one three-member Holm family. Adding the retina lowered log loss by 0.170 bits per person over raw clinical values (98.333% Bonferroni interval -0.104 to 0.423, Holm-adjusted $P = 0.38$), by 0.155 over glycemic context (-0.079 to 0.362, $P = 0.38$) and by 0.083 over the clinical-only state with that context (-0.167 to 0.338, $P = 0.41$). Threshold metrics are not shown because some of their cells hold fewer than 20 people. Resampling does not refit the encoder, groups or readouts. Recovering a target that contains retinal information does not establish retinal biological necessity, independent clinical utility or a validated subtype.

##### *Transported liver-stiffness profile*

We learn a clinical-only fold-4 direction in NHANES cycle J (2017 to 2018) and evaluate it in cycle L (August 2021 to August 2023). The overlapping pre-pandemic P release is excluded. Eligibility requires exact integer age 20 to 79, positive context and survey weights, at least two observed CBC fields and a complete qualified elastography exam. A qualified exam requires at least ten valid measurements, stiffness IQR/median strictly below 0.30 and a complete exam status, which incorporates the three-hour fasting rule.

The raw control has the same 43 transformed values and 43 flags. Both profiles receive ALT and AST along with the other blood tests that NHANES shares with BRAN. Chemistry values below the detection limit count as missing, and the CDC bridging equations were applied to the later cycle, including the one for ALT. In J, positive weights are normalized to sum to one, features are standardized, and both features and log stiffness are residualized against the weighted nuisance span. A ridge direction with unit penalty is then learned separately for state and raw features. Let $R_{C,w}$ be the weighted residualization operator and $\tilde{X}$ the J-standardized features.

$$\hat{\beta} = \arg\min_{\beta} \left\{ \left\| W^{1/2} \left( R_{C,w} \log(\text{kPa}) - R_{C,w} \tilde{X} \beta \right) \right\|^2 + \|\beta\|^2 \right\} \tag{S22}$$

$$q_i = \left( \tilde{X}_i - C_i A_C \right) \hat{\beta}, S_i = \frac{q_i - \text{mean}_{J,w}(q)}{\text{SD}_{J,w}(q)} \tag{S23}$$

$A_C$ is the frozen weighted nuisance-projection coefficient matrix learned in J. Applying it to a later-cycle row removes the nuisance component before that row’s score is computed.

Feature scales, nuisance projections, coefficients and the score center and SD from J are frozen before L is analyzed. J uses WTMEC2YR and L uses WTPH2YR from GHB_L. The base nuisance span contains female sex, XL probe, age/10 and its square, BMI/5 and its square, CAP/50 and its square, HbA1c and its square, log creatinine and its square, the observed fraction of the 21 laboratory fields and an intercept. CAP is obtained during elastography, so this is not a blood-only screening replacement.

$$\log\left(\text{kPa}_i\right) = \theta S_i + \gamma^T C_i + \varepsilon_i \tag{S24}$$

$$\text{percent difference} = 100 \left( \exp \theta - 1 \right) \tag{S25}$$

In L, coefficients come from survey-weighted regression with Taylor PSU variance over the full DEMO design roster and domain eligibility. Degrees of freedom are the PSU count minus the stratum count, 15 in the reported effects. Conditional 98.75% t intervals and Holm adjustment apply within the prespecified four-position family, in which the BRAN and raw profiles were each tested against log stiffness and against albuminuria, a spot urine albumin-to-creatinine ratio of at least 30 mg/g. The albuminuria model is a survey-weighted linear probability model whose nuisance span adds log stiffness and its square. The main estimates use all 4,506 eligible later-cycle participants. Neither profile was associated with albuminuria in 4,116 participants (BRAN 0.79 percentage points per SD, 98.75% CI -0.44 to 2.01, and raw 0.76, -0.49 to 2.01). Inference omits the uncertainty of learning the direction in J and of the bridging equations. The NHANES records used to train the encoder came from the 2005 to 2006 and 2007 to 2008 cycles, so neither cycle was training data.

The marker analysis was specified after the liver result was known. It uses the same learned profiles and is restricted to the 4,399 eligible later-cycle participants in whom platelet count, albumin, total bilirubin, ALT and AST were all observed and positive. In these participants it fits the base model, with the 14 base nuisance columns, and an extended model that adds the natural logs of the five markers and their squares (24 columns), with the same weights and survey design. The base estimates in these participants are 8.53% for the BRAN profile and 6.76% for the raw profile. The paired change is the extended profile coefficient minus the base profile coefficient in the same participants. Its variance is the Taylor PSU variance of the difference between the two models’ influence values for the profile coefficient, so it accounts for the correlation between the two estimates. On the log-stiffness scale the change was -0.008 (98.75% CI -0.060 to 0.043) for the BRAN profile and -0.083 (-0.131 to -0.036) for the raw profile. The two extended coefficients and the two paired changes form a separate post hoc four-position Holm family with 98.75% t intervals on 15 design degrees of freedom, distinct from the prespecified family. Neither the extended coefficients nor the paired changes estimate mediation, and their intervals also omit the uncertainty of learning the profiles.

Our first run of the liver and mortality analyses left ALT and AST out, because NHANES labels them in U/L and the BRAN input list in IU/L, which are the same unit. We reran both analyses with the two tests included and the same code, survey design and statistical tests, and the paper reports the rerun. The marker model then also gained ALT and AST. Supplementary Tables 7 and 8 give the results with and without the two tests.

##### *Exploratory survey series*

The liver analysis was one of a series of exploratory questions asked of frozen BRAN embeddings in public survey data in October 2026. Supplementary Table 5 lists every analysis in the series with its result. Before the liver result, 23 analyses estimated associations of BRAN-derived profiles with 12 other NHANES outcomes, one further analysis described which blood fields varied with a profile without testing an outcome, and two survey questions, one in NHANES and one in KNHANES, stopped before any estimate because too few people met their eligibility rules. Each analysis had a written protocol. Analyses 10, 11, 13 to 18, 20, 22 to 25 and 27 of Supplementary Table 5 included age, sex, race and ethnicity (RIDRETH1, with non-Hispanic White as the reference), education and poverty income ratio, along with covariates specific to each outcome. The others did not use race or ethnicity, and the released code gives the covariates of each analysis. Of the 23 association analyses, 18 reported Holm-adjusted P values within their own family of two to eight estimates with Bonferroni-level intervals, two reported Bonferroni intervals and one reported simultaneous bands for their family without P values, and two reported a single prespecified primary slope with an unadjusted 95% interval. No correction covers the whole series. A post hoc Holm correction across 48 positions in 12 study families covered eight of the association analyses, the stopped NHANES question and three studies outside the series, and positions without a P value entered it with $P = 1$. Of the seven BRAN estimates in these eight analyses whose Holm-adjusted P values were below 0.05 within their own families, three were no longer below 0.05 under it, namely timed symbol coding in 2013 to 2014 (0.12), two-hour challenge glucose in 2009 to 2010 (0.14) and first-morning urine albumin-to-creatinine ratio (0.18), and the other four stayed below 0.05. After the liver result, one further NHANES question was asked, on reported asthma attacks, and its interval included zero. The marker analysis followed.

Earlier analyses related other BRAN-derived axes to mortality, grip strength, phase angle, visual acuity, hearing and graded retinopathy in NHANES and KNHANES. Some of these associations had intervals that excluded zero and others did not.

##### *Clinical-state distance and mortality*

The frozen KNHANES-derived clinical distance is evaluated in NHANES 1999 to 2000, 2001 to 2002 and 2003 to 2004 in people aged 40 to 79, under the recorded rules for nonpregnant eligibility, positive weights and an outcome-free domain. Exposure is standardized by the NHANES Part H survey-weighted mean and SD. No retinal input is used. Follow-up runs from MEC examination to death or 31 December 2019, and cause-specific models censor deaths from other causes.

The healthy reference was the KNHANES 2022 fitting frame of adults aged 40 to 79 with no recorded diagnosis of hypertension, dyslipidemia, diabetes or kidney disease (items DI1_dg, DI2_dg, DE1_dg and DN1_dg) and BMI from 18.5 to under 30 $kg/m^2$, at least 1,500 people. The state came from the fold-0 encoder given typed age and 13 laboratory values (hematocrit, hemoglobin, MCH, MCHC, MCV, platelets, red cells, white cells, ALT, AST, urea nitrogen, creatinine and glucose), with glucose used only after at least 8 hours of fasting. Each state coordinate was standardized by the reference mean and SD, the standardized state was projected onto the reference principal components that explained 99% of variance (at most 20 components, ten in this frame), the age- and sex-specific reference mean was fitted for each coordinate on age, age squared, female sex and female sex times age, and the covariance was a Ledoit-Wolf estimate from the reference residuals. The exposure is the natural log of the Mahalanobis distance from that reference mean. NHANES supplies all 13 values.

The NHANES records used to train the encoder came from the 2005 to 2006 and 2007 to 2008 cycles, so these three cycles were not training data.

$$h_i(t) = h_{0,c(i)}(t) \exp\left(\theta D_i + \gamma^T C_i\right) \tag{S26}$$

A survey-weighted Breslow Cox model has a separate baseline hazard for each cycle. $D_i$ is the fixed standardized distance, not an estimated death probability. Base context includes a natural cubic age spline with boundary knots 40 and 85 and internal knots 50, 60 and 70, an age-top-code indicator, female sex, RIDRETH1 race and ethnicity with non-Hispanic White reference, smoking, education and poverty income ratio. The extended model adds 21 standardized log laboratory measurements and an any-missing indicator.

These laboratories are albumin, ALT, AST, total bilirubin, blood urea nitrogen, total carbon dioxide, chloride, creatinine, glucose, hematocrit, hemoglobin, MCH, MCHC, MCV, platelets, potassium, total protein, red cells, RDW, sodium and white cells. Taylor with-replacement PSU variance within masked strata uses a t reference with 44 design degrees of freedom. The two-position primary and eight-position secondary Holm families are kept separate. Hazard ratios are $\exp \theta$, and Fig. 5d displays $100(\exp \theta - 1)$, which is excess hazard rather than absolute risk. Injury mortality is the negative control, and truncation of follow-up at 120 months is a descriptive sensitivity analysis. Inference conditions on the exposure and does not establish a management benefit.

The same models were fitted in the NHANES 2009 to 2018 discovery cycles (15,914 people and 1,226 deaths). There, distance from health was the secondary exposure of a two-member Holm family. Each exposure first had to pass a transfer check, a survey-weighted correlation of at least 0.8 in KNHANES between the exposure computed with and without ALT and AST. Distance from health passed (0.90) and the primary exposure, a principal component of the shared state, did not (0.795). The 2009 to 2018 mortality linkage had been analyzed for other exposures before this analysis. A distance computed from raw laboratory values alone, and a model containing both BRAN and raw distances, were fitted as comparators in both periods (Supplementary Table 8). The public-use linkage codes 2015 to 2018 deaths only as heart disease, cancer or other causes.

#### External validation

##### *External-study roles*

Here, external means data from a source or a survey period that the encoder did not train on. We distinguish direct use of a native head, a readout fitted locally on the frozen state, and a profile or distance fixed beforehand and then tested for association (Supplementary Table 3). Extended Data Fig. 4 shows KNHANES, INSPIRE and HiRID, none of which contributed to training. The liver and mortality studies each follow a separate protocol. None of these studies uses retinal photographs, so none of them tests the combination of retinal and clinical inputs.

##### *KNHANES temporal recorded-condition detection*

The clinical-only fold-0 route receives typed age and 17 mapped inputs. These are BMI, blood urea nitrogen, HDL, HbA1c, direct LDL, triglycerides, ALT, AST, total cholesterol, creatinine, diastolic pressure, glucose, high-sensitivity CRP, height, systolic pressure, waist and weight. CBC and retina are absent. Readouts are fitted in 10,629 adults from 2022 and 2023 and evaluated in 5,607 adults aged 19 to 79 in 2024. Fewer than 20 further adults in each period had no usable input and were not scored. The seven available self-reported diagnosis endpoints are hypertension, dyslipidemia, diabetes, kidney disease, asthma, atopic dermatitis and allergic rhinitis. This is recorded-condition detection across survey years rather than prospective incidence prediction.

Outcome-blind PSU folds guide task-specific tuning of the logistic, ridge and fixed-grid GBM readouts. Tuning used three validation folds, logistic C from 0.01, 0.1 and 1 (at most 2,000 iterations), ridge $\alpha$ from 0.1, 1, 10 and 100 and four gradient-boosting settings (200 iterations, learning rate 0.1, 15 or 31 leaves and at least 20 or 80 samples per leaf), with ties going to the first grid point. Gradient boosting used random state 98401 without early stopping. Field removal used seed 93711, and the label-efficiency curves drew 20 label-stratified subsamples of 100, 250, 500 and 1,000 people with seed 98411. The two key secondary tests, label efficiency at 250 labels and hemoglobin estimation by a ridge readout on the state against gradient boosting with a noninferiority margin of 0.05 g/dL, form one Holm family. Fitting is unweighted, and augmented copies remain in the same PSU fold. The state GBM reuses the raw GBM setting. The primary contrast averages three patterns (natural availability, 50% field removal and no laboratory measurements), and a separate five-pattern average is descriptive. Survey-weighted AUROC contrasts use 1,000 stratified rescaled PSU-bootstrap weight rows with seed 98421, percentile 95% intervals and a minimum of 900 valid draws. Taylor design inference is applied to separate Hb MAE, bias and selected threshold summaries, not to the primary AUROC interval. The primary noninferiority margin is -0.010. The comparisons with few labels, including those in which BRAN trailed, are given in the legend of Extended Data Fig. 4. Inference excludes readout-fitting and label-subsample uncertainty.

Diagnoses are self-reported at the survey visit, and the timing of assays is known only by survey year.

##### *INSPIRE perioperative mortality adaptation*

INSPIRE provides a different perioperative care setting.[29] The study protocol specifies the first eligible operation per identified person, preoperative observations, index-hospital postoperative mortality and person-disjoint 60%, 20% and 20% fitting, calibration and test roles. We keep each person’s first operation by operation start time and exclude the person when any of their operations lacks a start time, when the admission of that operation has conflicting admission, discharge or death times across its records, when its admission, operating-room entry or operation start time is missing or out of order, when a recorded anesthesia start falls outside operating-room entry and operation start, or when its ASA class is 6, without moving to a later operation. We take the latest value of each laboratory variable from 30 days to 5 minutes before operating-room entry, erasing same-time conflicts, and count death in hospital after the operation start and no later than discharge as the outcome. Each person is assigned to the fitting, calibration or test role by a salted SHA-256 hash of the person identifier, with 60%, 20% and 20% of the hash range. The retained result uses a frozen fold-0 state and separately fitted logistic readouts for context alone, raw blood plus context and state plus context. The readouts use $C = 1$, lbfgs, 2,000 maximum iterations and no class balancing, followed by a calibration-role intercept correction on clipped fitting logits.

The context design contains typed age and four context variables (sex, ASA class, emergency status and surgical department, with department categories taken from the fitting role), and the other two readouts add 18 laboratory variables (albumin, alkaline phosphatase, ALT, AST, urea nitrogen, chloride, creatinine, CRP, glucose, hemoglobin, HbA1c, hematocrit, platelets, potassium, sodium, total bilirubin, total protein and white cells) or the 192-dimensional state. A recorded age that is a multiple of five enters as an interval from 2.5 years below it, floored at zero, to 2.4 years above it, and other ages enter as unknown. Of 99,886 people, 88,569 had an eligible first operation. The fitting role holds 52,931 people (241 deaths), the calibration role 17,886 (87 deaths) and the test role 17,752 (89 deaths). Intervals use the original 1,000-draw, two-comparison family with seed 98621 and fixed fitted components. The test role had been used in earlier analyses of BRAN. INSPIRE releases rounded laboratory values, so it cannot test blood-count estimation at full precision.

##### *HiRID direct and locally adapted Hb estimation*

The direct HiRID study evaluates reconstruction of concurrently observed Hb, not later deterioration.[30] It selects the earliest eligible routine Hb from zero through 24 hours inclusive and, for each permitted non-CBC chemistry, the latest eligible measurement in the preceding six hours inclusive. The seven chemistries are potassium, sodium, chloride, creatinine, total bilirubin, albumin and glucose. Two qualified Hb channels are converted to g/dL, and contemporaneous conflicts cause abstention. All CBC inputs are hidden, age is unknown and retinal input is absent. An eligible target without physiological input is not scored.

The encoder and native CBC head remain frozen, with no HiRID fitting, threshold selection or calibration. Inference uses 1,000 common full-denominator admission resamples with seed 92331, drawn before restriction to the scoring domain. Grouping by admission does not establish independence across repeated admissions of the same person. Low-Hb analysis uses measured Hb below 12 g/dL as a research stratum. The analysis scored 8,964 admissions.

The separate locally adapted HiRID study keeps the fold-0 encoder fixed and fits local readouts and split-conformal calibration. It compares native output, native output shifted by the median fitting-role error, raw ridge and state ridge, with a fixed ridge penalty $\alpha = 100$. It selects targets and inputs with the same code and timing rules as the direct study. Admissions are assigned to fitting, calibration and evaluation roles of 60%, 20% and 20% (5,493, 1,732 and 1,739 scored admissions) by a salted SHA-256 hash of the admission identifier, so a person with several admissions can contribute to more than one role. Readouts are fitted on scorable fitting-role admissions, the radius of each 90% interval is the conformal quantile of absolute errors in scorable calibration-role admissions, and errors and coverage are computed over scorable evaluation-role admissions, those with a target and at least one physiological input. Intervals use 1,000 common admission resamples with seed 92344 and at least 900 valid draws. The direct study scores every scorable admission and the local study only its evaluation role, so the change from 2.619 to 1.633 g/dL is not a paired gain in the same admissions.

##### *Inputs hidden for each diagnosis*

Each diagnosis’s defining measurements were erased from its inputs in every pattern, namely blood pressure for hypertension, total, HDL and LDL cholesterol and triglycerides for dyslipidemia, glucose and HbA1c for diabetes and urea nitrogen and creatinine for kidney disease.

#### **Statistical analysis**

##### *Paired uncertainty*

Unless a study states otherwise, bootstrap inference is fixed-fit and conditions on the fitted encoders, readouts, preprocessing and selection. For two estimators A and B, paired intervals are computed from within-draw differences, not by subtracting marginal interval endpoints.

$$\hat{\Delta} = \hat{\theta}^{A} - \hat{\theta}^{B}, \Delta^{(b)} = \theta^{A}(c_b) - \theta^{B}(c_b) \tag{S27}$$

$$\mathrm{CI} = \left[ Q_{\alpha/2}\left(\Delta^{(b)}\right), Q_{1-\alpha/2}\left(\Delta^{(b)}\right) \right] \tag{S28}$$

Intervals on the official AI-READI test split use 2,000 person-level bootstrap draws with seed 20261005. Supplementary Table 4 lists the seeds and settings of the other analyses.

##### *Resampling rules and software*

Intervals for detection, the foundation-model comparisons, missing fields, completion, condition pairs, the obesity groups, KNHANES, INSPIRE and both HiRID studies required at least 900 valid resamples.

The foundation-model comparison and mortality analyses used Python 3.12.4, PyTorch 2.12.1, NumPy 2.5.0, SciPy 1.18.0, scikit-learn 1.8.0 and timm 1.0.27, with TensorFlow 2.21.0 for Labrador. The obesity groups used umap-learn 0.5.8, and the condition networks used NetworkX 3.6.1.

### Supplementary Tables

#### Supplementary Table 1. The 43 clinical inputs of BRAN.

| Group | Input | Unit | Median (interquartile range) | Measured |
|---|---|---|---|---|
| Blood count | Hemoglobin | g/dL | 13.8 (12.9-14.7) | 97.7% |
| | Hematocrit | % | 42.0 (39.8-44.6) | 97.7% |
| | Red blood cells | $10^6$/µL | 4.7 (4.4-5.0) | 97.7% |
| | Mean corpuscular volume | fL | 90.7 (87.6-94.0) | 97.7% |
| | Mean corpuscular hemoglobin | pg | 29.9 (28.5-31.1) | 97.7% |
| | Mean corpuscular hemoglobin concentration | g/dL | 32.9 (32.2-33.5) | 97.7% |
| | Red cell distribution width | % | 13.1 (12.6-13.9) | 97.7% |
| | White blood cells | $10^3$/µL | 6.1 (5.1-7.4) | 97.7% |
| | Platelets | $10^3$/µL | 251.0 (210.0-296.0) | 97.7% |
| Blood chemistry | Glucose | mg/dL | 95.0 (85.0-114.0) | 98.0% |
| | Hemoglobin A1c | % | 5.8 (5.5-6.3) | 97.0% |
| | Total cholesterol | mg/dL | 172.0 (142.0-203.0) | 98.0% |
| | LDL cholesterol | mg/dL | 89.3 (65.0-115.7) | 98.0% |
| | HDL cholesterol | mg/dL | 54.0 (44.0-66.0) | 98.0% |
| | Triglycerides | mg/dL | 122.0 (87.0-178.0) | 98.0% |
| | Urea nitrogen | mg/dL | 15.0 (13.0-19.0) | 98.0% |
| | Creatinine | mg/dL | 0.82 (0.69-0.98) | 98.0% |
| | Creatinine to urea nitrogen ratio | ratio | 0.054 (0.044-0.066) | 98.0% |
| | Sodium | mmol/L | 140.0 (138.0-141.0) | 98.0% |
| | Potassium | mmol/L | 4.2 (4.0-4.4) | 98.0% |
| | Chloride | mmol/L | 102.0 (101.0-104.0) | 98.0% |
| | Total carbon dioxide | mmol/L | 26.0 (24.0-27.0) | 98.0% |
| | Total protein | g/dL | 7.0 (6.7-7.3) | 98.0% |
| | Albumin | g/dL | 4.3 (4.1-4.5) | 98.0% |
| | Globulin | g/dL | 2.6 (2.4-2.9) | 98.0% |
| | Albumin to globulin ratio | ratio | 1.7 (1.5-1.9) | 98.0% |
| | Total bilirubin | mg/dL | 0.5 (0.4-0.6) | 98.0% |
| | Alkaline phosphatase | IU/L | 70.0 (58.0-85.0) | 98.0% |
| | Alanine aminotransferase | IU/L | 18.0 (14.0-25.0) | 98.0% |
| | Aspartate aminotransferase | IU/L | 19.0 (16.0-23.0) | 98.0% |
| | High-sensitivity C-reactive protein | mg/L | 1.4 (0.6-3.7) | 98.0% |
| | NT-proBNP | pg/mL | 42.3 (36.0-94.0) | 98.0% |
| | Troponin T | ng/L | 7.8 (6.0-12.1) | 98.0% |
| Body and vital signs | Height | cm | 165.9 (160.0-173.2) | >99% |
| | Weight | kg | 80.3 (67.3-95.5) | >99% |
| | Body mass index | $kg/m^2$ | 28.3 (24.8-33.7) | >99% |
| | Waist circumference | cm | 99.8 (88.4-111.3) | >99% |
| | Hip circumference | cm | 107.0 (98.5-118.0) | >99% |
| | Waist to hip ratio | ratio | 0.92 (0.86-0.98) | >99% |
| | Systolic blood pressure | mmHg | 126.8 (116.5-137.4) | >99% |
| | Diastolic blood pressure | mmHg | 76.5 (70.0-83.0) | >99% |
| | Pulse, first reading | beats/min | 71.0 (63.0-79.0) | >99% |
| | Pulse, second reading | beats/min | 70.0 (62.0-78.0) | >99% |

Values and the share of participants with a measurement are for the 1,928 AI-READI development participants. Age enters separately. The creatinine to urea nitrogen ratio is as released by AI-READI.

### Supplementary Table 2. Cases of each condition.

| Cohort | Condition | Development or fitting group | Test group |
|---|---|---|---|
| AI-READI | Arthritis | 802 (41.8%) | 139 (39.6%) |
| | Cancer | 341 (17.8%) | 61 (17.4%) |
| | Cataracts | 575 (30.1%) | 113 (32.2%) |
| | Circulation problems | 160 (8.3%) | 44 (12.6%) |
| | Digestive problems | 428 (22.3%) | 88 (25.2%) |
| | Dry eye | 626 (32.6%) | 115 (32.9%) |
| | Elevated A1C | 986 (51.1%) | 216 (61.4%) |
| | Falls in prior year | 321 (16.7%) | 57 (16.2%) |
| | Glaucoma | 153 (8.0%) | 39 (11.2%) |
| | Hearing impairment | 287 (14.9%) | 44 (12.6%) |
| | Heart attack | 95 (4.9%) | 29 (8.3%) |
| | High blood pressure | 954 (49.6%) | 197 (56.0%) |
| | High cholesterol | 955 (49.9%) | 190 (54.4%) |
| | Kidney problems | 190 (9.9%) | 56 (15.9%) |
| | Low blood pressure | 108 (5.6%) | fewer than 20 |
| | Macular degeneration | 97 (5.1%) | 24 (6.9%) |
| | Mild cognitive impairment | 59 (3.1%) | fewer than 20 |
| | Obesity | 710 (37.4%) | 135 (38.7%) |
| | Osteoporosis | 249 (13.0%) | 42 (12.1%) |
| | Other heart issues | 252 (13.1%) | 65 (18.6%) |
| | Other neurological conditions | 151 (7.9%) | 28 (8.0%) |
| | Prediabetes | 477 (39.5%) | 78 (45.3%) |
| | Pulmonary problems | 264 (13.8%) | 39 (11.1%) |
| | Stroke | 85 (4.4%) | 23 (6.6%) |
| | Type 2 diabetes | 719 (37.3%) | 180 (51.1%) |
| | Urinary problems | 435 (22.6%) | 82 (23.4%) |
| KNHANES | Hypertension | 2,810 (26.4%) | 1,484 (26.5%) |
| | Dyslipidemia | 2,740 (25.8%) | 1,558 (27.8%) |
| | Diabetes | 1,227 (11.5%) | 716 (12.8%) |
| | Kidney disease | 249 (2.5%) | 133 (2.6%) |
| | Asthma | 319 (3.2%) | 178 (3.5%) |
| | Atopic dermatitis | 410 (4.2%) | 218 (4.2%) |
| | Allergic rhinitis | 1,718 (17.5%) | 853 (16.6%) |

Number of cases and percentage of the participants with a recorded answer. For AI-READI the groups are the 1,928 development participants and the 352 participants of the official test split. For KNHANES they are the 2022 to 2023 and the 2024 surveys. AI-READI records prediabetes only for people without type 2 diabetes. Counts below 20 are not shown.

#### Supplementary Table 3. What was fixed and what was fitted in each external study.

| Study | Fixed | Fitted or evaluated locally |
| --- | --- | --- |
| KNHANES | Fold-0 encoder | 2022 to 2023 readouts and tuning, evaluated in 2024 |
| INSPIRE | Fold-0 encoder | Local logistic readout and calibration-role intercept correction, then test |
| HiRID direct | Fold-0 encoder and native CBC head | No local fitting. Concurrent observed hemoglobin is evaluated |
| HiRID local | Fold-0 encoder | Ridge readouts with a fixed penalty and split-conformal intervals, fitted and calibrated on separate admission roles |
| NHANES liver | Fold-4 encoder and 2017 to 2018 profile direction | Later-cycle survey-adjusted profile association |
| NHANES mortality | Fold-0 encoder and prior distance exposure | 1999 to 2004 survey-adjusted Cox coefficients |

#### Supplementary Table 4. Training and analysis settings.

| Part | Setting | Value |
| --- | --- | --- |
| Data and model | Encoder fold | 0 for the condition networks, KNHANES, INSPIRE, HiRID and mortality, 4 for the obesity and liver analyses |
| | NHANES cycles used in training | 2005 to 2006 and 2007 to 2008, without ALT and AST |
| | Clinical inputs | 43 continuous values and their availability flags |
| | Retinal feature width | 384 |
| | Age features | 7 |
| | Hidden layer of every MLP | 128 units, SiLU |
| | State | 192 dimensions, 64 shared, 64 retinal-associated and 64 clinical-associated |
| | Outputs | 26 condition probabilities and 9 blood-count values |
| | Clinical likelihood | diagonal plus rank-3 covariance |
| | Log variance limits | -8 to 4 |
| | Trainable parameters | 478,160 |
| Training, first stage | Reconstruction | 1,500 updates, AdamW, learning rate $3 \times 10^{-4}$, weight decay $10^{-4}$, batch 96, seed 1701 + f |
| | Condition and blood-count heads | 1,500 updates, learning rate $10^{-4}$, batch 96, seed 92401 + f |
| Training, second and final stages | Updates | 3,000 per fold in each stage, weights after the last update kept |
| | Optimizer | AdamW, learning rate $5 \times 10^{-5}$, weight decay $10^{-4}$, gradient norm clipped at 5 |
| | Batches | 96 paired and 128 from the single-modality sources |
| | Seed | 95101 + f in fold f |
| | Pilot | 100 updates in fold 0, models discarded |
| | Loss weights | blood count 0.5, state preservation 0.1, visible values 0.1 |
| | Single-modality source weight | rises to 0.1 over 300 updates |
| | KL weight | rises to 0.001 over 300 updates |
| | Clinical fields hidden | 25%, 50% and 75% in turn |
| | Input routes | both modalities in three of five updates, then clinical only, then retina only |
| | Blood-count patterns hidden | one value, all nine or the red-cell values, each with and without the retina |
| | Reported age | kept 80%, five-year interval 10%, unknown 10% |
| Condition detection and foundation models | Bootstrap, conditions by input | 1,000 draws, seed 98571, at least 900 valid |
| | Bootstrap, foundation-model comparison | 1,000 draws, seed 91501, at least 900 valid |
| | Condition-family tests | 12 one-sided tests, Holm at 0.05 |

| Part | Setting | Value |
|---|---|---|
| | Tuned logistic readouts | 13 values of C from $10^{-4}$ to $10^{2}$, five inner folds, at most 5,000 iterations |
| | Perceptron readouts | 16 or 64 hidden units, penalty 1,000, 100, 10 or 1, learning rate $10^{-3}$, batch 128, at most 100 epochs, patience 10 epochs, seed 20261001 |
| | Labrador | at most 64 tokens per person, 1,024 features |
| | Reduced combined models | 64 principal components |
| | Bonferroni families | five logistic, four perceptron and three retina-only comparators |
| | Age check | 20 repeats of five inner folds, seeds 20261221 to 20261240, 1,000 draws, seed 20261106 |
| | Official test split | 2,000 draws, seed 20261005 |
| Blood-count completion | Ridge comparators | 13 values of α from $10^{-2}$ to $10^{4}$, five inner folds, seed 20261001 |
| | Predicted sex | C of 0.001, 0.01, 0.1 or 1, five folds, at most 5,000 iterations, seed 20261002 |
| | Bootstrap, errors | 1,000 draws, seed 99221, at least 900 valid |
| | Conformal intervals | 90%, half of each held-out fold for calibration, at least 20 calibration values |
| | Bootstrap, intervals | 1,000 draws, seed 98351, at least 900 valid |
| | Referral threshold | 0.1, fold-0 model |
| Missing clinical fields | Removal in the test | 25%, 50% and 75% of observed fields, seed 93711 |
| | Comparator training copies | five per participant, seed 97301 + f, age seed 97331 |
| | Gradient boosting | 200 iterations, learning rate 0.05, 15 leaves, at least 20 samples per leaf, L2 penalty 1, 255 bins, seed 97501 + f |
| | Imputation by chained equations | five imputations, 10 rounds, tolerance $10^{-3}$, seed 97401 + 10 f + imputation index |
| | Logistic readouts | C of 0.01, 0.1, 1 or 10, at most 5,000 iterations |
| | Retinal principal components | 64 |
| | Bootstrap | 1,000 draws, seed 98551, at least 900 valid |
| Condition networks | Profile rule | at least 100 people, 20 cases and 20 noncases |
| | Bootstrap | 1,000 draws, seed 20261021, at least 900 complete |
| | Pairs tested together | 300 |
| Obesity groups | UMAP | eight dimensions, 30 neighbors, minimum distance 0.1, 200 epochs, seed 93501 |
| | K-means | three clusters, 20 starts, at most 300 iterations, seed 93501 |
| | Stability | 20 refits, at least 18 successful, median at least 0.75 and 2.5th percentile at least 0.50 |
| | Glucose comparisons | five tests, Holm, 1,000 draws, seed 106122, 99% intervals |
| | Recovery readouts | C = 1, at most 2,000 iterations, tolerance $10^{-8}$, seed 106222 |
| | Recovery comparisons | three tests, Holm, 1,000 draws, seed 106222, 98.333% intervals |
| Liver stiffness | Main family | four tests, BRAN and raw profiles against stiffness and albuminuria, Holm, 98.75% intervals |
| | Participants | 4,506, and 4,399 with all five markers |
| | Design degrees of freedom | 15 |
| | Adjustment columns | 14, and 24 with the five markers |
| | Marker family, post hoc | four tests, Holm, 98.75% intervals |
| | Albuminuria | urine albumin-to-creatinine ratio of at least 30 mg/g |
| Distance from health and mortality | Healthy reference | KNHANES 2022, ages 40 to 79, no recorded hypertension, dyslipidemia, diabetes or kidney disease, BMI 18.5 to under 30, at least 1,500 people |
| | Laboratory values in the state | 13, glucose only after at least 8 hours of fasting |
| | Reference components | 99% of variance, at most 20, ten used |
| | Transfer check | weighted correlation of at least 0.8 |
| | Design degrees of freedom | 44 |
| KNHANES | Tuning | three folds of sampling units |
| | Logistic and ridge readouts | C of 0.01, 0.1 or 1, at most 2,000 iterations, α of 0.1, 1, 10 or 100 |
| | Gradient boosting | 200 iterations, learning rate 0.1, 15 or 31 leaves, at least 20 or 80 samples per leaf, seed 98401 |

| Part | Setting | Value |
|---|---|---|
| | Field removal | seed 93711 |
| | Few-label curves | 20 subsamples of 100, 250, 500 and 1,000 people, seed 98411 |
| | Noninferiority margins | -0.010 in macro AUROC and 0.05 g/dL in hemoglobin error |
| | Key secondary tests | two, one-sided, Holm |
| | Bootstrap | 1,000 draws of sampling units, seed 98421, at least 900 valid |
| INSPIRE | Laboratory window | 30 days to 5 minutes before operating-room entry |
| | Roles | 60% fitting, 20% calibration and 20% test, by person |
| | Inputs | age and four context variables, with 18 laboratory variables or the 192-dimensional state |
| | Readouts | C = 1, at most 2,000 iterations |
| | Bootstrap | 1,000 draws, seed 98621, two comparisons |
| HiRID | Direct use | 1,000 draws, seed 92331, at least 900 valid |
| | Local fitting | ridge $\alpha$ = 100, roles of 60%, 20% and 20%, 90% intervals, 1,000 draws, seed 92344, at least 900 valid |

f is the number of the outer fold, 0 to 4. Every seed is given as used in the code release.

#### Supplementary Table 5. Exploratory analyses of BRAN profiles in survey data.

| No. | Cohort and cycles | Outcome and unit | Profile | Estimate (interval) | P | Correction |
|---|---|---|---|---|---|---|
| 1 | NHANES, learned 2005 to 2006, tested 2007 to 2008 | Reported tiredness (DPQ040, 0 to 3), DPQ040 points per discovery score SD | F, fold 4 | 0.045 (95% CI 0.022 to 0.066) | none | none for the primary slope |
| 2 | NHANES, 2007 to 2008 | Blood fields that vary with the F profile | F, fold 4 | descriptive, no outcome tested | none | simultaneous bands across blood fields |
| 3 | NHANES, 2007 to 2008 | Reported tiredness within hemoglobin of at least 13 g/dL and few other symptoms, DPQ040 points per discovery score SD | F, fold 4 | 0.036 (95% CI -0.005 to 0.077) | none | simultaneous bands, 2 |
| 4 | NHANES, 2009 to 2010 | Reported tiredness (DPQ040, 0 to 3), DPQ040 points per discovery score SD | F, fold 4 | 0.040 (95% CI 0.011 to 0.066) | none | none for the primary slope |
| 5 | NHANES, 2007 to 2008 and 2009 to 2010 | Reported tiredness after adjustment for C-reactive protein, DPQ040 points per discovery score SD | F, fold 4 | 0.038 (97.5% CI 0.014 to 0.064) | none | Bonferroni intervals, 2 |
| 6 | NHANES, 2011 to 2012 and 2013 to 2014 | Measured grip strength, kg per discovery score SD | F, fold 4 | -1.156 (98.75% CI -2.312 to -0.001) | 0.012 | Holm, 4 |
| 7 | NHANES, 2011 to 2012 and 2013 to 2014 | Appendicular lean soft tissue (DXA), kg per discovery score SD | F, fold 4 | 0.016 (98.75% CI -0.192 to 0.223) | 0.84 (1.0) | Holm, 4 |
| 8 | KNHANES, 2010 to 2012 | Usual-activity limitation | none | stopped before any estimate | none | none |
| 9 | NHANES, 2011 to 2012 and 2013 to 2014 | Grip strength given appendicular lean soft tissue, kg per discovery score SD | F, fold 4 | -0.833 (99.375% CI -2.428 to 0.761) | 0.61 (1.0) | Holm, 8 |
| 10 | NHANES, 2011 to 2012 and 2013 to 2014, ages 60 to 79 | Timed symbol coding (DSST correct matches), correct matches per discovery score SD | F, fold 4 | -2.09 (98.75% CI -3.20 to -0.99) | 0.00018 (0.0027) | Holm, 4 |
| 11 | NHANES, 2011 to 2012 and 2013 to 2014, ages 60 to 79 | Timed symbol coding after adding grip strength, correct matches per discovery score SD | F, fold 4 | -1.94 (99.375% CI -3.19 to -0.69) | 0.0010 (0.0064) | Holm, 8 |
| 12 | NHANES, 2009 to 2010 and 2011 to 2012 | FEV1 response to albuterol | none | stopped before any estimate | none | none |

| No. | Cohort and cycles | Outcome and unit | Profile | Estimate (interval) | P | Correction |
|---|---|---|---|---|---|---|
| 13 | NHANES, 1999 to 2002 | Cystatin C, percent difference per reference SD | RT, fold 0 | -2.09 (97.5% CI -3.09 to -1.09) | 0.000062 (0.0015) | Holm, 2 |
| 14 | NHANES, 2009 to 2010 and 2011 to 2012 | Two-hour glucose after an oral glucose challenge, mg/dL per reference SD | RT, fold 0 | 6.58 (98.75% CI 1.08 to 12.08) | 0.0078 (0.14) | Holm, 4 |
| 15 | NHANES, 2009 to 2010 | First-morning urine albumin-to-creatinine ratio, percent difference per reference SD | RT, fold 0 | -4.62 (97.5% CI -8.00 to -1.13) | 0.010 (0.18) | Holm, 2 |
| 16 | NHANES, 2011 to 2012 and 2013 to 2014, ages 60 to 79 | Symbol coding slope minus delayed word recall slope, outcome SD per discovery score SD | F, fold 4 | -0.052 (98.75% CI -0.154 to 0.051) | 0.54 (1.0) | Holm, 4 |
| 17 | NHANES, 2009 to 2010 and 2011 to 2012 | Two-hour challenge glucose with the glucose input erased, mg/dL per reference SD | RT-E, fold 0 | 6.73 (99.375% CI 0.56 to 12.90) | 0.013 | Holm, 8 |
| 18 | NHANES, 2013 to 2014 | Two-hour challenge glucose, mg/dL per reference SD | RT-E, fold 0 | 3.26 (97.5% CI -0.70 to 7.23) | 0.12 | Holm, 2 |
| 19 | NHANES, NHANES III baseline and repeat examinations | Repeat postchallenge glucose, mg/dL per reference SD | RT-E, fold 0 | 3.41 (97.5% CI -1.25 to 8.07) | 0.17 | Holm, 2 |
| 20 | NHANES, learned 2011 to 2012, tested 2013 to 2014 | Task balance, symbol coding minus delayed recall, task-balance units per score SD | FS, fold 4 | 0.081 (97.5% CI -0.002 to 0.165) | 0.057 | Holm, 2 |
| 21 | NHANES, 1999 to 2004 | Monofilament-insensate foot sites, insensate sites per reference SD | RT, fold 0 | -0.029 (97.5% CI -0.067 to 0.009) | 0.17 | Holm, 2 |
| 22 | NHANES, developed 2009 to 2012, evaluated 2015 to 2016 | Abnormal challenge results found at a 20% testing workload, abnormal results per 100 eligible people | RT-E, fold 0 | 0.194 (98.333% CI -0.723 to 1.318) | none | Bonferroni intervals, 3 |
| 23 | NHANES, 1999 to 2002 | Cystatin C after lean tissue and urine markers, percent difference per reference SD | RT, fold 0 | -1.83 (98.75% CI -3.15 to -0.49) | 0.0033 | Holm, 4 |
| 24 | NHANES, 1999 to 2002 | Cystatin C with spline creatinine, percent difference per reference SD | RT, fold 0 | -1.62 (98.75% CI -2.84 to -0.38) | 0.0048 | Holm, 4 |
| 25 | NHANES, learned 2011 to 2012, tested 2013 to 2014 | Relation between fasting insulin and two-hour glucose, mg/dL per insulin doubling per modifier SD | FS, fold 4 | -0.805 (97.5% CI -2.900 to 1.289) | 0.71 | Holm, 2 |
| 26 | AI-READI development participants | Recorded mesopic contrast and photopic acuity | none | stopped before any estimate, not a survey question | none | none |
| 27 | NHANES, 2011 to 2012, ages 40 to 69 | High-frequency minus speech-frequency hearing threshold, dB per reference SD | RT, fold 0 | 0.588 (97.5% CI -0.798 to 1.973) | 0.37 | Holm, 2 |
| 28 | NHANES, learned 2017 to 2018, tested August 2021 to August 2023 | Liver stiffness (and albuminuria in the same family), percent difference in geometric mean stiffness per discovery SD | L, fold 4 | 8.38 (98.75% CI 5.45 to 11.40) | $2.1 \times 10^{-6}$ | Holm, 4 |
| 29 | NHANES, learned 2009 to 2010, tested 2011 to 2012 | Reported asthma attack in the past year among adults with current asthma, percentage points per profile SD | A, fold 4 | 2.11 (97.5% CI -6.05 to 10.27) | 1.0 | Holm, 2 |
| 30 | NHANES, August 2021 to August 2023 | Liver stiffness with five blood markers added (post hoc), percent difference in geometric mean stiffness per discovery SD | L, fold 4 | 7.63 (98.75% CI 1.60 to 14.02) | 0.0076 | Holm, 4, post hoc |

Analyses are in the order in which their results were recorded. Rows 1 to 27 came before the liver result, row 28 is the liver analysis and rows 29 and 30 followed it. Each estimate is the prespecified primary quantity of the analysis or, where none was named, its first BRAN estimate, with the interval that analysis used. P values are Holm adjusted within the family of the analysis, and a value in parentheses is adjusted across 48 positions from 12 study families, where that correction applies. The profiles are F, tiredness, FS, learned within that analysis from the full clinical-only state, RT, a blood profile taught by the retina in AI-READI, RT-E, the same profile with the ordinary glucose input erased, L, liver stiffness, and A, reported asthma attacks. The correction column gives the method and the number of estimates in the family. Rows 28 and 30 include ALT and AST (Supplementary Table 7). The other NHANES analyses were run without these two tests.

#### Supplementary Table 6. Condition pairs in the two versions of the network analysis.

| Participants | Pair | Similarity, clinical input | Similarity, combined input | Change (simultaneous 95% interval) | Adjusted P |
| --- | --- | --- | --- | --- | --- |
| 25 conditions, prediabetes left out | Osteoporosis and cataracts | 0.741 | 0.370 | -0.370 (-0.731 to -0.010) | 0.037 |
| | Digestive problems and obesity | -0.689 | -0.345 | 0.344 (-0.052 to 0.741) | 0.162 |
| Earlier version, prediabetes kept and no one with type 2 diabetes | Osteoporosis and cataracts | 0.740 | 0.346 | -0.394 (-0.919 to 0.131) | 0.547 |
| | Digestive problems and obesity | -0.506 | 0.011 | 0.518 (0.003 to 1.032) | 0.046 |

Similarity is the cosine between two adjusted condition profiles. The intervals and P values are adjusted for all 300 pairs of each version. Fig. 5a shows the first version.

#### Supplementary Table 7. Liver stiffness with and without ALT and AST.

| Run | Profile inputs | Markers added | Participants | BRAN profile, % | Raw profile, % |
| --- | --- | --- | --- | --- | --- |
| Reported in the paper | with ALT and AST | none | 4,506 | 8.38 (5.45 to 11.40) | 5.94 (3.44 to 8.50) |
| | with ALT and AST | five | 4,399 | 7.63 (1.60 to 14.02) | -1.76 (-6.84 to 3.59) |
| First run | without | none | 4,506 | 6.08 (3.01 to 9.24) | 2.62 (1.08 to 4.18) |
| | without | three | at least 4,400 | 3.56 (0.70 to 6.51) | 1.14 (-1.50 to 3.84) |
| Checks | with ALT and AST | three | at least 4,400 | 6.69 (4.40 to 9.03) | 5.10 (2.63 to 7.64) |
| | without | five | 4,399 | 2.71 (-0.05 to 5.55) | 0.34 (-2.31 to 3.08) |

Percent difference in liver stiffness per SD of the profile, with 98.75% confidence intervals. The three markers are platelet count, albumin and total bilirubin, and the five add ALT and AST. The checks change only the profile inputs or only the markers.

### Supplementary Table 8. Distance from health and all-cause mortality in NHANES.

| Period | Model | With ALT and AST | Without ALT and AST |
|---|---|---|---|
| 1999 to 2004, 7,619 people and 2,654 deaths | BRAN distance alone | 1.374 (1.320 to 1.432) | 1.375 (1.324 to 1.428) |
| | BRAN distance with laboratory tests added | 1.188 (1.113 to 1.267) | 1.221 (1.135 to 1.313) |
| | Raw laboratory distance alone | 1.383 (1.320 to 1.450) | 1.373 (1.314 to 1.434) |
| | Both distances, BRAN term | 1.248 (1.138 to 1.369) | 1.298 (1.179 to 1.429) |
| | Both distances, raw term | 1.122 (1.013 to 1.244) | 1.074 (0.967 to 1.194) |
| 2009 to 2018, 15,914 people and 1,226 deaths | BRAN distance alone | 1.594 (1.504 to 1.690) | 1.541 (1.454 to 1.633) |
| | BRAN distance with laboratory tests added | 1.366 (1.225 to 1.524) | 1.382 (1.229 to 1.553) |
| | Raw laboratory distance alone | 1.672 (1.561 to 1.790) | 1.632 (1.515 to 1.758) |
| | Both distances, BRAN term | 1.310 (1.134 to 1.512) | 1.268 (1.103 to 1.457) |
| | Both distances, raw term | 1.276 (1.083 to 1.502) | 1.288 (1.086 to 1.526) |

Hazard ratios per SD of distance with 95% confidence intervals. The paper reports the results with ALT and AST. The laboratory tests added number 21 with ALT and AST and 19 without them. The 2009 to 2018 cycles were the discovery period.
